# External validation of D-DATS for device-aided therapy referral in Parkinson’s disease

**DOI:** 10.64898/2026.12.28.26371595

**Authors:** Harmen R. Moes, Erik Buskens, Axel Portman, Barbera van Harten, Mirjam van Kesteren, Tjeerd Mondria, Laura K. Teune, Erik van Wensen, Marieke van Onna, Mirella Schilperoord, Agnes A.A.C.M. Wertenbroek, Marleen C. Tjepkema-Cloostermans, Lucille D.A. Dorresteijn, Gerton Lunter, Teus van Laar

**Author notes:** **Corresponding author: H.R. Moes**, M.D., University Medical Center Groningen, Department of Neurology, 9713 GZ Groningen, The Netherlands.

## Abstract

Timely referral of patients with Parkinson’s disease (PD) for device-aided therapy (DAT) remains challenging for general neurologists. The Dutch Device-Aided Therapy Screening tool (D-DATS) was developed for this purpose but required external validation. In this cross-sectional study in four Dutch non-university hospitals, D-DATS was compared with the 5-2-1 criteria and MANAGE-PD. Anonymized vignettes of 164 DAT-naive PD patients were assessed for DAT referral by five DAT-experienced neurologists. Twenty-five patients (15.2%) were deemed eligible. D-DATS demonstrated excellent discrimination (AUROC 0.94; 95% CI: 0.90-0.97) and moderate calibration in-the-large, with a tendency to overestimation. At a cut-off of 5.8, sensitivity was 92%, specificity 90%, and positive predictive value (PPV) 62%. The 5-2-1 criteria and MANAGE-PD had 96% sensitivity, specificities of 58% and 42%, and PPVs of 29% and 23%, respectively. Decision curve analysis favored D-DATS at all clinically relevant thresholds. D-DATS identifies PD patients in secondary care who may benefit from DAT referral.

## Introduction

Parkinson’s disease (PD) is the second most common neurodegenerative disorder for which there is currently no curative treatment (1,2). Worldwide, the prevalence of PD is expected to increase substantially in the coming years, placing an increasing burden on healthcare systems (2,3).

The symptomatic treatment of PD mainly consists of dopaminergic medication, i.e., levodopa mostly being the treatment of first choice (4). In the first few years after PD diagnosis, patients usually benefit from oral and/or transdermal pharmacological treatments (5). However, as the disease progresses, motor complications such as response fluctuations and troublesome dyskinesias develop (6). These motor complications are attributed to, among other things, a narrowing therapeutic window and erratic gastric emptying. Motor complications can initially be managed by adjusting the medication regimen, for example, by adding a dopamine agonist, MAO-B inhibitor, COMT inhibitor, or amantadine, by increasing the dosing frequency, or by prescribing extended-release preparations (5,7).

However, at some point, the medication regimen can no longer be optimized further, thus impairing adequate management of motor complications. When a PD patient reaches this stage of the disease, device-aided therapy (DAT) may be considered (8). The term DAT refers to deep brain stimulation (DBS), continuous subcutaneous administration of apomorphine (CSAI), and continuous administration of levodopa/carbidopa intestinal gel (LCIG) or levodopa/carbidopa/entacapone intestinal gel (LECIG). More recently, continuous subcutaneous infusion of foslevodopa/foscarbidopa has been approved, although its long-term safety profile is still being established (9). Current guidelines consider DBS of the subthalamic nucleus the most extensively studied DAT, with strong evidence for improving motor complications and quality of life (8).

All of these treatments reduce motor complications, and improve both ‘on’ time without troublesome dyskinesia, and quality of life (8–10). This requires that general neurologists and other healthcare providers accurately and timely identify and refer PD patients to a center that can administer DAT. This means not referring the patient too early (i.e., the medication regimen can still be optimized), but also not referring the patient too late (i.e., the motor complications have been present for a long time and the patient has developed contraindications to certain DATs) (11). Despite the importance of timely referral, general neurologists experience this as difficult (12). In addition, there is considerable regional and international variation in referral patterns for DAT, with evidence of both under-referral and over-referral (11).

To improve the referral of PD patients potentially eligible for DAT, a series of clinical decision rules have been formulated over the past two decades. Examples of such tools include those for identifying possible candidates for DBS (FLASQ-PD and Stimulus), a tool for identifying patients with advanced PD (5-2-1 criteria) (13), and a tool for identifying patients possibly eligible for any DAT (MANAGE-PD) (11,14,15). However, the appropriateness of using DBS-specific tools to identify possible candidates for other DATs is debatable (11). Furthermore, general tools like the 5-2-1 criteria and MANAGE-PD have been the subject of criticism due to their low positive predictive value (PPV) and considerable methodological limitations in development and validation (16,17).

In our previous study, we used logistic regression analysis to develop a simplified clinical scoring system for identifying PD patients who may be eligible for referral for DAT (18). This tool is now known as the Dutch Device-Aided Therapy Screening tool (D-DATS) (11). D-DATS is based on a multivariable logistic regression model but uses a simplified scoring system derived from three clinical factors: the levodopa equivalent daily dose (LEDD), the presence of response fluctuations, and the occurrence of troublesome dyskinesias (18). In the development study, D-DATS outperformed the 5-2-1 criteria at every possible cut-off value, but external validation was still awaited (18).

Here, we present the results of our external validation study in which we evaluated the performance of the D-DATS in identifying PD patients eligible for referral for DAT. Furthermore, we compared the D-DATS performance with the 5-2-1 criteria and MANAGE-PD.

## Methods

This study followed the TRIPOD+AI reporting guideline for clinical prediction models (19), which supersedes the TRIPOD 2015 statement (20), and methodological guidance on external validation from a recent BMJ series (21). The completed TRIPOD+AI checklist is provided as Supplementary Table 1.

The Medical Ethics Review Committee of the University Medical Center Groningen confirmed that the Medical Research Involving Human Subjects Act (Dutch: WMO) did not apply to this study (METc 2020/437), and local approval was obtained from all participating hospitals. Written informed consent was obtained from all patients in the primary analysis. The study was conducted in accordance with the Declaration of Helsinki.

### Study design

We conducted a cross-sectional diagnostic study with prospective data collection in a secondary care setting at non-university hospitals in the northeastern part of the Netherlands (four hospitals, six sites in total). None of the participating centers had been involved in the development study of D-DATS (18). The study was conducted between April 2021 and February 2023. Clinical data were collected prospectively from April 2021 until November 2022.

Consecutive PD patients attending a general outpatient clinic for a control visit were evaluated, and their characteristics were systematically documented by a neurologist, PD nurse, nurse practitioner, or technical physician (healthcare professional, HCP). The participating hospitals were requested to enroll the first 50 consecutive PD patients. Consecutive enrollment of unselected patients from routine clinical practice was used to enhance generalizability to similar secondary care settings.

The collected data were converted into anonymous patient vignettes, which were then evaluated by an expert panel to determine their eligibility for referral for DAT (reference standard). To ensure accurate outcome classification, the expert panel included five neurologists with expertise in Parkinson’s disease and DAT. Expert panel reviews were conducted in three plenary meetings (14 March 2022, 16 November 2022, and 20 February 2023).

### Participants

Patients were eligible for participation if they were aged >18 years and had a diagnosis of levodopa-responsive PD according to the Movement Disorders Society (MDS) diagnostic criteria (22). Patients who had previously been treated with any form of DAT were excluded.

HCPs were allowed to participate in data collection if they were officially registered as a general neurologist, or as a PD nurse, nurse practitioner, or technical physician working under the supervision of a general neurologist. None of the neurologists from the participating hospitals were part of the expert panel. No financial compensation was provided to participating HCPs or patients.

### Data collection and management

Study data were collected and managed using REDCap (Research Electronic Data Capture), a secure, web-based software platform designed to support data capture for research studies, hosted at the University Medical Center Groningen (23,24). Access to the respective data capture forms was granted to HCPs via unique web links connected to a unique study number. Patients received a questionnaire by e-mail or on paper, according to their preference, and returned paper questionnaires by regular mail to the participating center.

Before statistical analysis, data were exported from REDCap as CSV files. The levodopa equivalent daily dose (LEDD) was calculated using the conversion factors published by Jost et al. (25). The frequency of levodopa intake was defined as the number of daily doses of levodopa-containing medication (including extended-release formulations) and was obtained from the medical records. As-needed doses, e.g., dispersible levodopa formulations without a fixed dosing schedule, were counted as a maximum of one administration per day, for both the LEDD and the frequency of levodopa intake. For further details on the LEDD calculations, see Supplementary Note 1 and Supplementary Table 2.

Because the D-DATS coefficients in the development study (18) were derived using the LEDD convention of Esselink et al. (26), we also calculated the D-DATS scores according to this earlier convention. Comorbidities were recorded as free text, from which the Charlson Comorbidity Index was calculated for descriptive purposes only.

### Outcome

The primary outcome, i.e., reference standard of this evaluation study, was defined as ‘eligibility of patients for referral to a specialized center for additional evaluation regarding treatment with DAT’. This was based on the judgment of the expert panel using a two-step approach (27).

The expert panel consisted of five neurologists with extensive experience in treating PD patients and using DAT. Inter-rater reliability of the individual expert assessments was quantified using Fleiss’ kappa (28), with a 95% confidence interval derived from 1000-fold bootstrap resampling. One expert (TvL) was an officially registered movement disorders specialist. The remaining four were general neurologists with a subspecialty interest in movement disorders and substantial hands-on experience with DAT. The expert panel in this validation study had the same composition as in the development study. The panel composition and the assessment procedure are described in Supplementary Note 2, and the characteristics of the experts are presented in Supplementary Table 3. One neurologist (TvL) had expertise in DBS, LCIG, and CSAI; one (MvK) in LCIG infusion; one (BvH) in LCIG and CSAI; and two (AP and TM) in CSAI. The experts did not receive financial compensation for their participation in the study.

**Step 1: Individual assessment.** Each expert individually assessed all patient vignettes. The patient vignette information was presented using a standardized layout on an interactive PDF form (created with Adobe InDesign). The experts were blinded to the HCP’s assessment of eligibility for DAT referral. Furthermore, information on medication use was presented unedited, i.e., there was no calculation of the levodopa equivalent daily dose (LEDD) or the total number of daily levodopa intakes. The D-DATS score was not calculated prior to the expert assessments and, therefore, was not shown to the experts. The experts sent their completed interactive PDF forms to the coordinating researcher (HRM), who subsequently selected the cases for discussion in a plenary session.

**Step 2: Plenary session.** The experts met in plenary session to discuss the selected cases. This case selection included vignettes in which the HCP and/or an expert had indicated that the patient was eligible for referral to DAT (see Supplementary Fig. 1). During the plenary session, consensus on the selected cases was reached via voting rounds. If no consensus could be reached, at least a majority of the votes had to be present to determine the final assessment.

### Predictors

During the consultation visit at the outpatient clinic, the HCP documented clinical and demographic characteristics of included patients using the electronic study inclusion form. This form covered demographics, motor symptoms, non-motor symptoms, and the medication regimen (see Supplementary Table 4 for the complete list of all vignette variables). Patients who had signed the informed consent form were invited to complete a supplementary questionnaire. This questionnaire included the Dutch version of the NMS-Quest (29) and 10 additional questions (8 items from the 39-item Parkinson’s Disease Questionnaire (PDQ-39) (30) and 2 on eating or drinking and on getting out of bed or out of a car; see Supplementary Note 3). These 10 items were scored on a 5-point Likert scale (never/occasionally/sometimes/often/always; range 0-40). The HCP together with the coordinating researcher (HRM) reviewed the medical records to obtain additional information on sex, age, current medication, medication history, and medical history. The collected clinical variables were chosen to maintain consistency with the D-DATS development study and to have sufficient data to calculate scores for the 5-2-1 criteria and MANAGE-PD. These clinical data were used to construct the patient vignettes. In addition, the HCP was asked to indicate whether they considered the patient eligible for referral for DAT, although this judgment was not presented on the patient vignettes.

### Comparator tools

The 5-2-1 criteria were applied as published (13): positive if any of ≥5 oral levodopa doses/day, ≥2 hours of “off” time per waking day, or ≥1 hour of troublesome dyskinesia per waking day. MANAGE-PD scores were calculated according to the published algorithm (14). Because our data collection did not include all symptom severity and frequency scores required by the MANAGE-PD algorithm, we made several clinically plausible assumptions to estimate the missing values (detailed in Supplementary Note 3). Missing values were imputed by random sampling with equal probability for each possible outcome. To account for the resulting uncertainty, a Monte Carlo simulation with 1000 iterations was performed using a fixed random seed for reproducibility. To jointly capture both sampling uncertainty and imputation uncertainty, a single Monte Carlo draw per patient was incorporated into each of the 1000 bootstrap resamples. Point estimates represent the mean across bootstrap iterations, and 95% confidence intervals the 2.5th and 97.5th percentiles (Supplementary Note 3).

### Sample size calculation

A minimum of approximately 10 outcome events per predictor variable has traditionally been recommended for optimal validation of multivariable models (31). The D-DATS includes three variables. Therefore, we determined that the study should comprise at least 30 PD patients with the outcome of interest. A prevalence of ‘eligibility for DAT referral’ of 10-13% among DAT-naive PD patients in a non-university general outpatient clinic was used to estimate the required study size, which was calculated to be between 230 and 300 patients.

### Missing data and sensitivity analyses

The primary research analysis included only cases with complete patient characteristics for the HCP assessment, patient questionnaire and medication data. Cases in which at least one of these clinical variables was missing were excluded.

Because test performance measures such as sensitivity and specificity vary with the prevalence and distribution of disease in a population, a phenomenon known as the spectrum effect (32), we performed two sensitivity analyses to assess the impact of case-mix variation on model performance. For the first sensitivity analysis, cases with missing values were imputed using a combination of automated imputation and clinical profile matching. In addition, to broaden the case-mix towards less advanced disease, 40 hybrid vignettes were constructed through LEDD-stratified selection from a retrospective chart review (see Supplementary Note 4 for details). In the third plenary meeting, hybrid cases were mixed with complete cases. The experts were blinded to this distinction.

**Sensitivity analysis 1: all cases.** To assess the stability of screening tool performance across a broader case-mix, a sensitivity analysis was performed including all cases (N=250), comprising complete cases plus cases with imputed data.

**Sensitivity analysis 2: excluding Center D.** During the study, it was observed that the percentage of patients eligible for referral for DAT was higher in one participating center, Center D, compared to the other centers. At the time of the study, Center D offered DBS and LCIG and therefore received DAT referrals from other surrounding general hospitals. Center D was included in the primary analysis as it was a non-university hospital, consistent with the target setting. However, because it also provided DAT services and received tertiary referrals, a sensitivity analysis was performed on the all-cases set, excluding patients from Center D (N=210).

**Retrospective chart review.** To evaluate potential selection bias and to inform hybrid case construction, a retrospective chart review was performed in 2022 on 101 consecutive PD patients from the outpatient clinic of Center C. Data collected included age, sex, duration of PD, levodopa intake frequency, and medication use, from which LEDD was calculated using the conversion factors by Jost et al. (25). The characteristics of the retrospective cohort and their comparison with the prospective cohort are presented in Supplementary Table 6 and Supplementary Fig. 2. The data from these retrospective cases were used to create 40 additional patient vignettes through LEDD-stratified random selection (Supplementary Table 7 and Supplementary Fig. 3). The case-mix of the resulting sensitivity analysis sets is summarized in Supplementary Table 8.

### Statistical analyses

Statistical analyses were performed using Python 3.13 (NumPy 2.4, Pandas 2.3, Scikit-learn 1.8 for discrimination analysis; dcurves 1.1 for decision curve analysis; Matplotlib 3.10, Seaborn 0.13 for visualization), R 4.5 (CalibrationCurves package 3.1 for calibration analysis), and Microsoft Excel from Office 365.

### Descriptive statistics

Patient demographics were examined using descriptive statistics. Continuous variables that were normally distributed were summarized as mean with standard deviation (SD), while non-normally distributed variables were summarized using median and interquartile range (IQR). Categorical and ordinal variables were described as number and percentage.

### Discrimination

The area under the receiver operating characteristic curve (AUROC) was calculated. The 95% confidence interval (CI) of the AUROC was obtained through 1000-fold non-parametric bootstrap resampling. In the D-DATS development study, we had not established a cut-off for the tool, but an arbitrary score of 6.4 was presented for illustration only (18). The definitive cut-off for D-DATS was therefore determined in this validation study. The optimal cut-off was identified using Youden’s index (the score maximizing the sum of sensitivity and specificity). If Youden’s index was identical to two decimal places at multiple possible cut-offs, we selected the cut-off with the highest F1 score (i.e., the harmonic mean of sensitivity and PPV).

### Calibration

Predicted probabilities for calibration analysis were calculated using the original regression coefficients from the development study (18): intercept = –6.05, *β*_LEDD_ = 0.0028 per mg (equivalent to 0.28 per 100 mg), *β*_RF_ = 2.46 for response fluctuations, and *β*_TD_ = 2.11 for troublesome dyskinesias. These exact coefficients differ slightly from the simplified integer weights used in the clinical D-DATS scoring system (where *β*_RF_ = *β*_TD_ = 2 and *β*_LEDD_ ≈ 0.003/mg). The relationship between the clinical D-DATS score and the predicted probability is illustrated in Supplementary Fig. 5.

Calibration was assessed graphically and quantitatively. Calibration plots were constructed, including a flexible logistic calibration curve with 95% confidence intervals and a histogram showing the distribution of predicted probabilities, as recommended (21). Calibration was quantified using the calibration slope (ideal value = 1) and calibration intercept (ideal value = 0), with 95% confidence intervals. Recalibration was performed by logistic regression of the outcome on the linear predictor of the original model.

### Decision curve analysis

Decision curve analysis (DCA) (33) was performed to compare the clinical utility of D-DATS with the 5-2-1 criteria and MANAGE-PD. In short, DCA compares the net benefit of screening tools for a range of threshold values. At any given threshold, the tool with the higher net benefit is preferred (34). Additional information on DCA, including a step-by-step guide for interpreting decision curves, can be found at www.decisioncurveanalysis.org.

## Results

### Participants and outcome

In the period between April 2021 and November 2022, a total of 222 electronic case report forms (eCRFs) were received from six different sites (Figure 1). Blank eCRFs (n = 12) were discarded. Of the remaining 210 cases, 164 patients had complete data and were included in the primary analysis.

**Figure 1.**
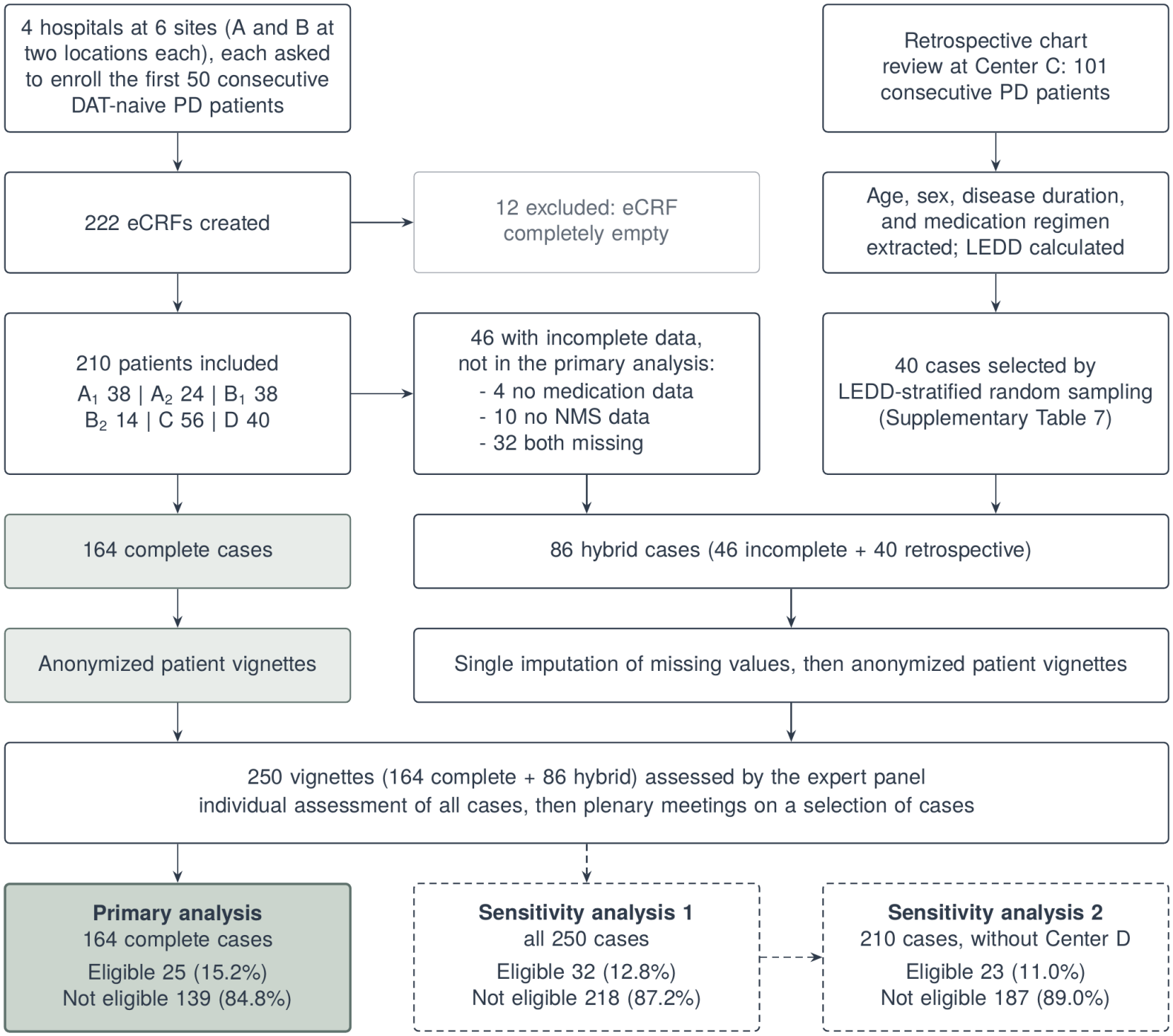
Flow diagram of participant inclusion. A total of 222 electronic case report forms were received from six sites, of which 164 complete cases were included in the primary analysis, together with 86 hybrid cases (46 imputed + 40 retrospective) in the sensitivity analyses. Sensitivity analysis 2 is the all-cases set without Center D (40 cases, of which 9 eligible). Dashed outlines mark the sensitivity analysis sets.

For the sensitivity analyses, 46 cases with incomplete data were combined with 40 cases randomly selected from the retrospective chart review (stratified by LEDD), resulting in 86 hybrid cases. After imputation, these hybrid cases were converted to complete vignettes, yielding a total of 250 vignettes (164 complete + 86 hybrid cases) for assessment by the expert panel. The characteristics of the retrospective cohort and details of the hybrid case construction are presented in Supplementary Note 4.

In the primary analysis, the expert panel deemed 25 of the 164 cases eligible for referral for DAT, corresponding to a point prevalence of 15.2% (95% CI: 10.5-21.5%). The sensitivity analyses yielded prevalences of 12.8% (95% CI: 9.2-17.5%; sensitivity analysis 1, N = 250) and 11.0% (95% CI: 7.4-15.9%; sensitivity analysis 2, N = 210).

The agreement between HCP assessment and expert panel verdict is presented in Supplementary Table 10 (Cohen’s Kappa: 0.45, indicating moderate agreement). The inter-rater reliability of the individual expert assessments was moderate to substantial (Fleiss’ kappa: 0.60, 95% CI: 0.49-0.70; unanimous agreement in 126 of 164 cases, 76.8%).

### Patient characteristics

The patient and disease characteristics of the primary analysis are shown in Table 1. The mean age of the patients was 70.2 years (SD: 8.0). The majority of the patients were male (61.0%). The mean disease duration was 6.0 years (SD: 4.1), with longer disease duration in the group of patients eligible for referral for DAT (mean duration of disease: 9.3 years (SD: 3.1) vs 5.4 years (SD: 4.0)).

**Table 1:** Patient and disease characteristics.

| Characteristic | All (N=164) | Eligible (N=25) | Not Eligible (N=139) |
|---|---|---|---|
| **Demographics** |  |  |  |
| Male sex | 100 (61.0%) | 12 (48.0%) | 88 (63.3%) |
| Age, years | 70.2 (SD: 8.0) | 69.8 (SD: 8.9) | 70.3 (SD: 7.9) |
| Disease duration, years | 6.0 (SD: 4.1) | 9.3 (SD: 3.1) | 5.4 (SD: 4.0) |
| Lives independently | 160 (98.2%)* | 23 (92.0%) | 137 (99.3%) |
| **Comorbidity†** |  |  |  |
| CCI 0 | 120 (74.1%) | 17 (68.0%) | 103 (75.2%) |
| CCI 1 | 25 (15.4%) | 4 (16.0%) | 21 (15.3%) |
| CCI 2-3 | 14 (8.6%) | 3 (12.0%) | 11 (8.0%) |
| CCI ≥4 | 3 (1.9%) | 1 (4.0%) | 2 (1.5%) |
| **Medication** |  |  |  |
| Levodopa doses n/day | 4.5 (SD: 1.4) | 6.2 (SD: 1.2) | 4.2 (SD: 1.2) |
| LEDD, mg/day‡ | 853 (SD: 464) | 1349 (SD: 327) | 764 (SD: 428) |
| Levodopa use | 162 (98.8%) | 25 (100%) | 137 (98.6%) |
| Dopamine agonist | 65 (39.6%) | 19 (76.0%) | 46 (33.1%) |
| MAO-B inhibitor | 3 (1.8%) | 1 (4.0%) | 2 (1.4%) |
| COMT inhibitor | 17 (10.4%) | 6 (24.0%) | 11 (7.9%) |
| Amantadine | 10 (6.1%) | 6 (24.0%) | 4 (2.9%) |
| **Motor symptoms** |  |  |  |
| Response fluctuations - no | 104 (63.4%) | 2 (8.0%) | 102 (73.4%) |
| Response fluctuations - predictable | 45 (27.4%) | 12 (48.0%) | 33 (23.7%) |
| Response fluctuations - unpredictable | 15 (9.1%) | 11 (44.0%) | 4 (2.9%) |
| Treatment-resistant tremor | 9 (5.5%) | 1 (4.0%) | 8 (5.8%) |
| Troublesome dyskinesias - no | 137 (83.5%) | 8 (32.0%) | 129 (92.8%) |
| Troublesome dyskinesias - yes | 27 (16.5%) | 17 (68.0%) | 10 (7.2%) |
| Off periods - no | 120 (73.2%) | 7 (28.0%) | 113 (81.3%) |
| Off periods - yes | 44 (26.8%) | 18 (72.0%) | 26 (18.7%) |
| Off time ≥2 h/day | 28 (17.1%) | 12 (48.0%) | 16 (11.5%) |
| Freezing during on | 15 (9.1%) | 6 (24.0%) | 9 (6.5%) |
| Impaired balance during on | 44 (26.8%) | 14 (56.0%) | 30 (21.6%) |
| **Non-motor symptoms** |  |  |  |
| Visual hallucinations | 20 (12.2%) | 7 (28.0%) | 13 (9.4%) |
| Impulse control disorders | 8 (4.9%) | 5 (20.0%) | 3 (2.2%) |
| Depression/anxiety | 20 (12.2%) | 8 (32.0%) | 12 (8.6%) |
| PD dementia - none | 153 (93.3%) | 22 (88.0%) | 131 (94.2%) |
| PD dementia - mild | 9 (5.5%) | 3 (12.0%) | 6 (4.3%) |
| PD dementia - moderate | 2 (1.2%) | 0 (0.0%) | 2 (1.4%) |
| PD dementia - severe | 0 (0.0%) | 0 (0.0%) | 0 (0.0%) |
| **Questionnaires and functional status** |  |  |  |
| NMS-Quest total§ | 6.5 (IQR: 6.0) | 8.5 (IQR: 4.8) | 6.0 (IQR: 6.0) |
| PDQ-39 subset score (range 0-40) | 9.9 (SD: 6.0) | 14.8 (SD: 6.6) | 9.0 (SD: 5.4) |
| ADL impairment - moderate/severe‖ | 19 (11.6%) | 11 (44.0%) | 8 (5.8%) |

Values expressed as number (percentage) or mean (SD) or median (IQR). \*N=163 for lives independently (1 missing). †N=162 for Charlson Comorbidity Index (2 missing). ‡LEDD calculated using conversion factors by Jost et al. (25). §N=160 for NMS-Quest (4 excluded due to more than 10% missing items). ‖ADL impairment as rated by the HCP.

As expected, patients deemed eligible for referral for DAT had a higher occurrence of response fluctuations, troublesome dyskinesias, off periods, and ADL impairment compared to patients who were not eligible for DAT referral. The frequency of treatment-resistant tremor did not differ between the two groups.

### Comparison with development data

Table 2 shows the characteristics of the cases from the primary analysis (current validation study) and the development study.

**Table 2:** Comparison of validation and development cohorts.

| Characteristic | Validation (N=164) | Development (N=259) |
|---|---|---|
| **Demographics** |  |  |
| Male sex, n (%) | 100 (61.0%) | 168 (65.9%) |
| Age, years, mean (SD) | 70.2 (8.0) | 68.0 (9.6) |
| Disease duration, years, mean (SD) | 6.0 (4.1) | 5.0 (4.5) |
| Lives independently, n (%) | 160 (98.2%) | 241 (93.4%) |
| **Medication** |  |  |
| LEDD, mg/day, mean (SD) | 830 (452) | 611 (366) |
| **Motor symptoms** |  |  |
| Response fluctuations (any), n (%) | 60 (36.6%) | 58 (23.0%) |
| Troublesome dyskinesias, n (%) | 27 (16.5%) | 25 (9.7%) |
| Off periods, n (%) | 44 (26.8%) | 41 (16.5%) |
| **Outcome** |  |  |
| Eligible for DAT referral, n (%) | 25 (15.2%) | 17 (6.6%) |

LEDD according to Esselink et al. (26) in both cohorts. With conversion factors by Jost et al. (25), mean LEDD in the validation cohort was 853 (SD 464) mg/day. Development study data from Moes et al. (18). Percentages are of patients with non-missing data.

The proportion of patients eligible for DAT referral was higher in the validation cohort than in the development cohort (15.2% vs 6.6%). This may be related to the longer mean disease duration, the higher LEDD, and the more frequent occurrence of motor complications in the validation cohort. Other characteristics appear to be broadly similar.

### Performance of D-DATS

#### Discrimination

Figure 2 shows the distribution of D-DATS scores from the primary analysis, overall and stratified by eligibility for DAT referral. The mean D-DATS score of patients who were eligible for referral for DAT was higher than the mean score of non-eligible patients (7.25 vs 2.97, respectively). The AUROC of D-DATS was 0.94 (95% CI: 0.90-0.97) in the primary analysis (Figure 3), 0.95 (95% CI: 0.93-0.98) in sensitivity analysis 1, and 0.97 (95% CI: 0.94-0.99) in sensitivity analysis 2. With LEDD calculated according to the convention of Esselink et al. (26), AUROC was unchanged (0.94; Supplementary Note 1). Center-level heterogeneity in patient characteristics is reported in Supplementary Note 6 (Supplementary Table 11) and illustrated in Supplementary Fig. 6.

**Figure 2.**
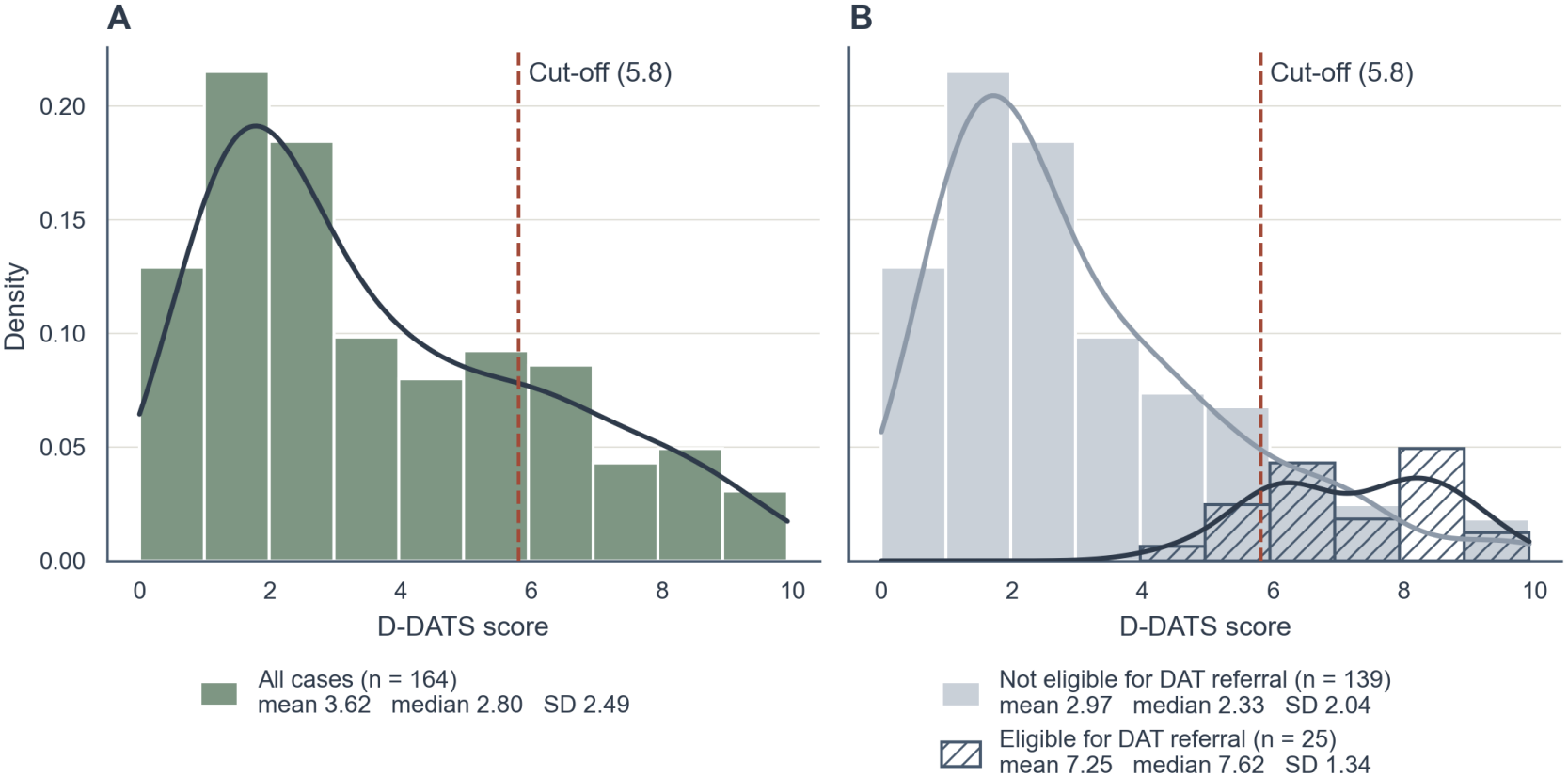
Distribution of D-DATS scores in the primary analysis (N=164). (A) All cases. (B) Scores stratified by expert-determined eligibility for DAT referral. Bars show density, with kernel density estimates overlaid. Legends give the mean, median and standard deviation of each group.

**Figure 3.**
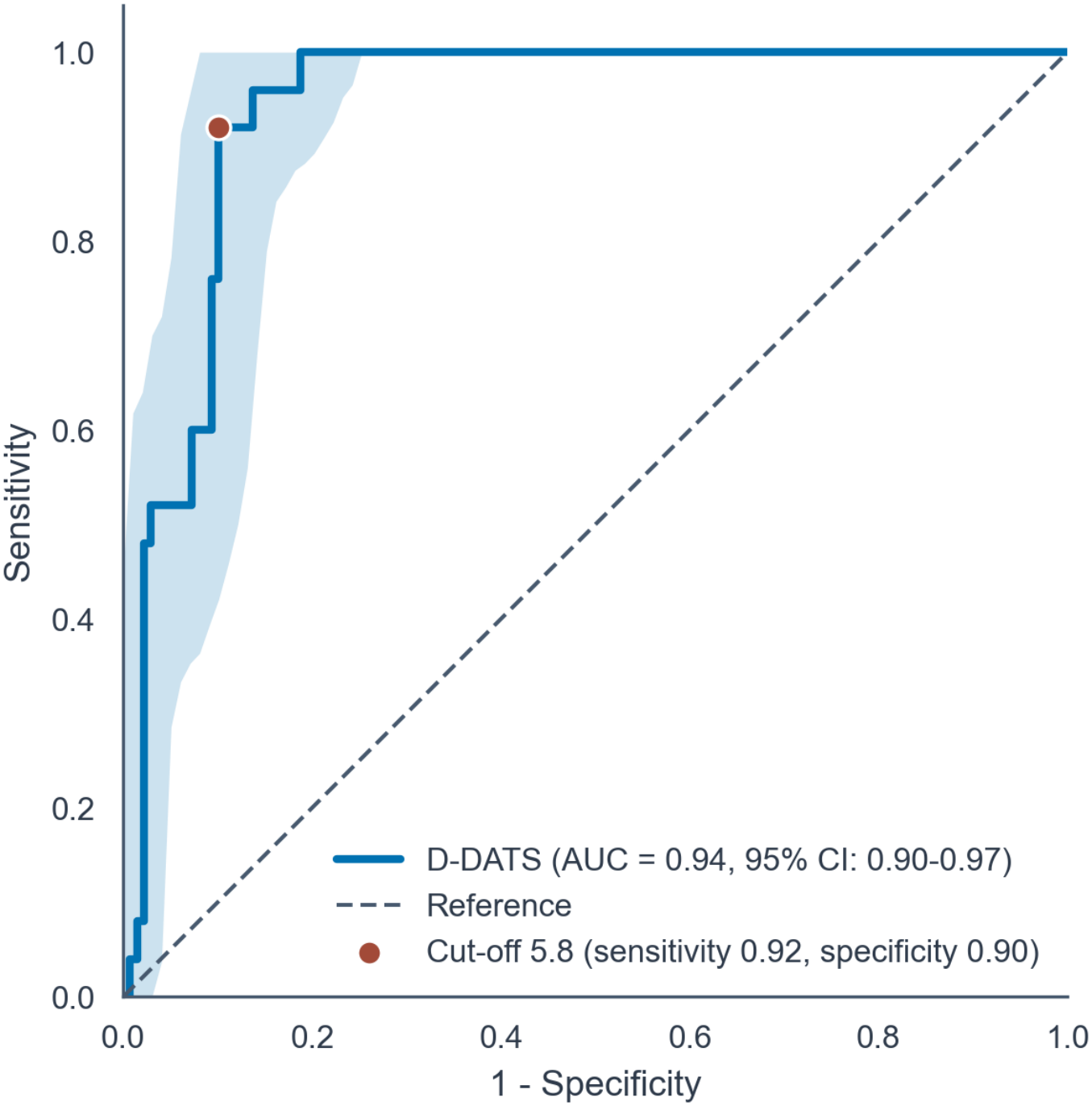
Receiver operating characteristic (ROC) curve of D-DATS in the primary analysis (N=164). AUROC = 0.94 (95% CI: 0.90-0.97). Confidence band based on 1000-fold bootstrap resampling. The dot marks the recommended cut-off of 5.8 (sensitivity 92%, specificity 90%).

Youden’s index was highest at D-DATS cut-offs of 5.8 and 5.3 (Youden’s index 0.82 for both, rounded to two decimal places; Supplementary Fig. 4). The F1 score was highest at the cut-off of 5.8 (0.74 vs 0.71 at the cut-off of 5.3). Therefore, we chose 5.8 points as the cut-off. The classification performance of D-DATS at 5.8 and 5.3 and at the illustrative development-study cut-off of 6.4, with 95% confidence intervals, is reported in Supplementary Table 9.

#### Calibration

Figure 4 shows the calibration curve of D-DATS. Calibration analysis using the original regression coefficients from the development study revealed a calibration slope of 0.86 (95% CI: 0.55-1.17), a calibration intercept of –1.16 (95% CI: –1.77 to –0.54), and an observed-to-expected (O/E) ratio of 0.66 (95% CI: 0.48-0.84).

**Figure 4.**
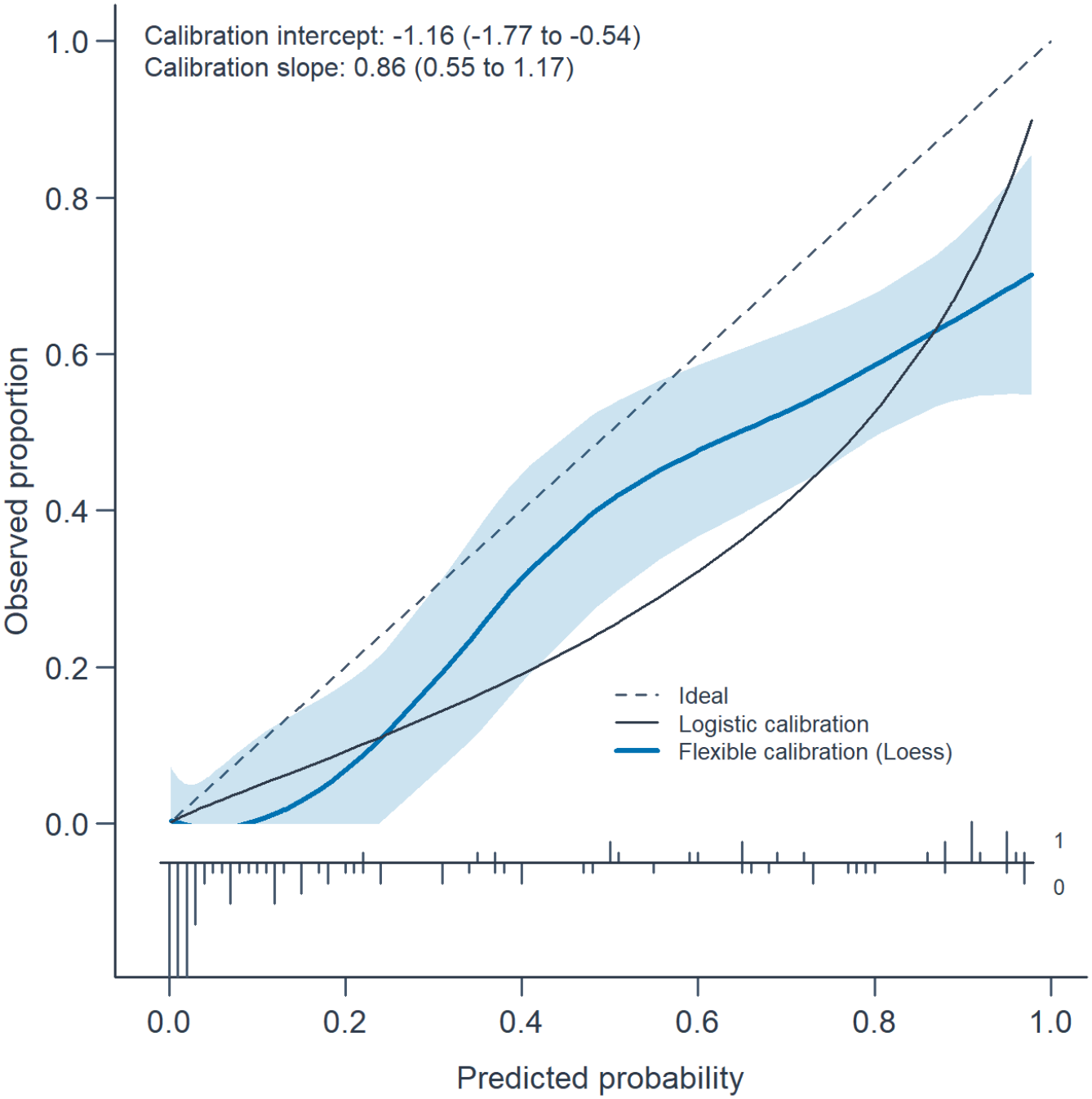
Calibration curve of D-DATS (primary analysis, N=164). The diagonal dashed line represents perfect calibration. The flexible calibration curve with 95% confidence band is shown, along with a histogram of predicted probabilities.

The O/E ratio of 0.66 indicates that D-DATS overestimates the probability of eligibility for DAT referral. In total, 25 patients were considered to be eligible, while 38 patients were expected based on the model predictions. This overestimation is consistent with the negative calibration intercept. After recalibration, the model is logit(p) = –1.09 + 0.86 × LP. Recalibration changes the predicted probabilities but not the rank order of the patients, so the AUROC and the classification at 5.8 remain the same.

Supplementary Fig. 5 shows the relationship between the D-DATS score and the estimated probability of eligibility for referral for DAT.

### Comparison of screening tools

Table 3 shows the classification performance of D-DATS, the 5-2-1 criteria, and MANAGE-PD. At the cut-off of 5.8, D-DATS demonstrated a sensitivity of 92% with a specificity of 90%, resulting in a PPV of 62% and NPV of 98%. The 5-2-1 criteria and MANAGE-PD showed higher sensitivity (both 96%) but substantially lower specificity (58% and 42%, respectively) and PPV (29% and 23%, respectively). NPV was high across all three tools (98-99%).

**Table 3:** Classification performance of screening tools.

| Tool | Sensitivity, % (95% CI) | Specificity, % (95% CI) | PPV, % (95% CI) | NPV, % (95% CI) |
|---|---|---|---|---|
| **D-DATS (cut-off 5.8)** | 92 (74-99) | 90 (84-94) | 62 (45-78) | 98 (94-100) |
| **5-2-1 criteria** | 96 (80-100) | 58 (49-66) | 29 (19-40) | 99 (93-100) |
| **MANAGE-PD†** | 96 (86-100) | 42 (34-50) | 23 (15-32) | 98 (94-100) |

PPV = positive predictive value; NPV = negative predictive value. For D-DATS and the 5-2-1 criteria, estimates are the observed proportions in the 164 complete cases with exact (Clopper-Pearson) binomial 95% CIs.
†MANAGE-PD classification was determined using Monte Carlo simulation (n=1000 iterations) to handle missing severity and frequency data required by the MANAGE-PD algorithm (see Supplementary Note 3). Point estimates represent means across bootstrap iterations. Results shown are for complete cases (N=164).

Decision curve analysis (Figure 5) showed that D-DATS had a higher net benefit than the 5-2-1 criteria and MANAGE-PD for all clinically relevant thresholds. The three tools had comparable net benefits for lower thresholds, i.e., when the “cost” of a false-negative referral (not referred when actually eligible) is considered to be approximately 50 times greater than the “cost” of a false-positive referral (referred when actually ineligible; threshold probability: 2% [odds of 2% = 1: 49]).

**Figure 5.**
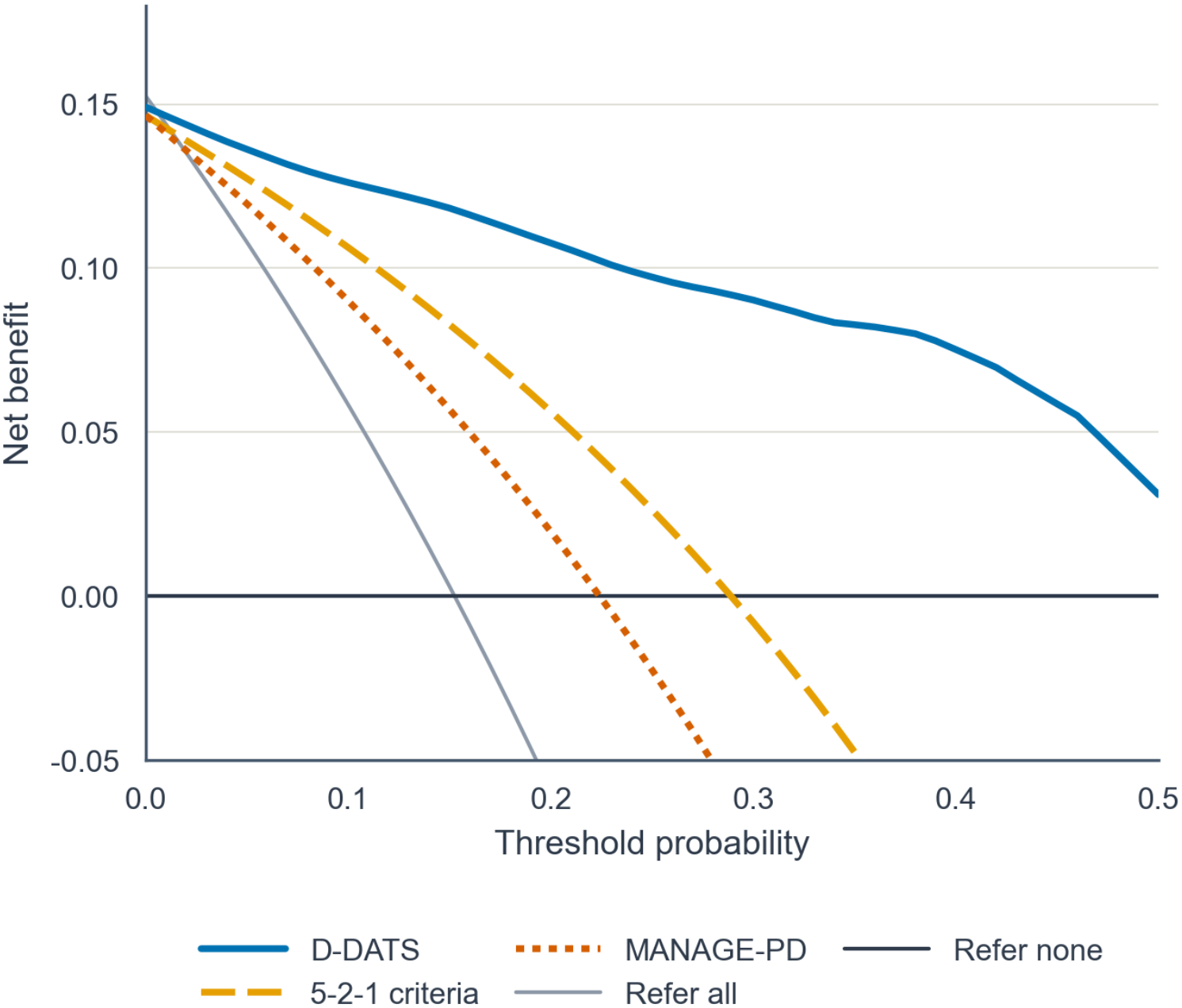
Decision curve analysis comparing D-DATS (predicted probability), the 5-2-1 criteria, and MANAGE-PD. Decision curve analysis shows the clinical value of a model across different threshold probabilities, which is defined as the predicted risk at which a clinician or patient would decide to refer for DAT evaluation. Net benefit summarizes the tradeoff at some threshold probability between correctly identifying patients who would benefit and avoiding unnecessary referral of those who would not. D-DATS demonstrates higher net benefit across all clinically relevant threshold probabilities.

## Discussion

We presented results of an external validation study of the D-DATS screening tool for device-aided therapy referral in Parkinson’s disease patients. This study had four main findings. First, D-DATS demonstrated excellent discriminative performance, with an AUROC of 0.94, supporting its ability to distinguish between PD patients who are and are not eligible for DAT referral. Second, the prevalence of eligibility for DAT referral in secondary care (15.2%) was higher than in the development cohort (6.6%), yet D-DATS maintained its discrimination across this different case-mix. Third, D-DATS demonstrated higher specificity and positive predictive value than both the 5-2-1 criteria and MANAGE-PD, while maintaining acceptable sensitivity. Fourth, decision curve analysis confirmed higher clinical utility of D-DATS across all clinically relevant threshold probabilities.

The AUROC of 0.94 is consistent with the development study, which reported an AUROC of 0.97 (18). The slight decrease is expected and falls within the commonly observed range of performance attenuation in external validation studies (35). The higher prevalence of eligibility for DAT referral in the validation cohort (15.2% vs 6.6%) may partly be explained by the inclusion of a center that offered DAT (including DBS) and therefore received referrals from surrounding hospitals, potentially attracting more advanced patients. However, among the complete cases without this center, the prevalence was still 14.0% (18 of 129). The difference is also consistent with a more severe case-mix in the validation cohort, with more frequent response fluctuations (36.6% vs 23.0%, Table 2). The sensitivity analysis excluding Center D also showed excellent discrimination (AUROC 0.97).

The cut-off of 5.8 was lower than the cut-off of 6.4 reported in the development study, which had been explicitly described as an arbitrary, illustrative threshold (18). This difference in cut-off value likely reflects the higher prevalence of eligibility for DAT referral and the different case-mix in the validation cohort, which included patients with higher LEDD and more frequent motor complications. Based on the results of this validation study, we recommend a D-DATS cut-off of 5.8 for use in secondary PD care. The calibration slope did not deviate significantly from 1, so there is no indication of overly extreme predictions. The intercept and the O/E ratio indicated an overestimation of the predicted probability of eligibility, as was also the case in the development study (18). For clinical use, D-DATS is intended as a score with a fixed cut-off, whereas the predicted probability of eligibility (expressed as a percentage) is less suitable for this purpose. As a result, calibration has little impact on its clinical utility in practice.

The decision curve analysis confirmed that D-DATS had higher net benefit than both the 5-2-1 criteria and MANAGE-PD, indicating that D-DATS would result in considerably fewer unnecessary referrals while largely maintaining its ability to identify eligible patients for DAT referral. Importantly, if a potentially eligible patient is missed the first time, this may be picked up during a next outpatient visit, still within the therapeutic time window, because the disease progresses slowly.

Several screening tools have been developed to identify PD patients who may benefit from DAT, including the CDEPA (Cuestionario De Enfermedad de Parkinson Avanzada) questionnaire, the 5-2-1 criteria, MANAGE-PD, FLASQ-PD (Florida Surgical Questionnaire for Parkinson Disease), and the Stimulus tools (11). In our cohort, the 5-2-1 criteria demonstrated high sensitivity (96%) but low specificity (58%) and a positive predictive value of only 29%, meaning that approximately seven out of ten patients flagged as “positive” would not be deemed eligible for DAT referral by expert assessment. This is consistent with our previous methodological critique (17). Two other studies did find higher specificity for the 5-2-1 criteria, but these studies are only partially comparable to our current study. Duda et al. (36) scored the 5-2-1 criteria as positive only if all three criteria were met (conjunction), and their cohort consisted of patients referred for DAT evaluation. Saengphatrachai et al. (37) evaluated the 5-2-1 criteria at a tertiary center with a high prevalence of 37%. In addition, they used the diagnosis of “advanced PD,” as assessed by only one movement disorder specialist, as the reference standard rather than “eligibility for DAT referral.”

In response to our critical letter (17), the authors of the 5-2-1 validation study (13) clarified that the criteria were “not developed to screen patients with PD for device-aided therapy eligibility” but rather to identify patients “inadequately controlled by oral medications” (38). However, this distinction is often lost in clinical practice. Ledingham et al. (39) provided further support in a longitudinal evaluation of 943 participants with sporadic PD from the PPMI cohort. In this study, 18.6% met stricter eligibility criteria (i.e., the OFF periods and dyskinesias had to be disabling and refractory to medication) or had disabling levodopa-resistant tremor. Under the standard 5-2-1 criteria, this was 27.3%. The authors concluded that the criteria “may overestimate DAT eligibility if used in isolation.”

Similarly, MANAGE-PD demonstrated high sensitivity (96%) but the lowest specificity (42%) and positive predictive value (23%) among the three tools. Although the complete decision tree was published as a supplement to the original study (14), several decision nodes require detailed symptom frequency data that are not routinely collected, limiting both reproducibility and practical feasibility in clinical settings. Duda et al. (36) reported that 47.1% of 260 DAT-naive patients were classified as MANAGE-PD Category 3, further illustrating the high rate of positive screens.

The differences in performance may partly reflect the development methodology. Both the 5-2-1 criteria and MANAGE-PD were developed through industry-sponsored Delphi consensus panels, whereas D-DATS was developed independently using data-driven modeling. In our cohort, the 5-2-1 criteria and MANAGE-PD had high sensitivity but low specificity, resulting in a risk of over-referral. D-DATS, by contrast, produces clinically plausible classifications. For example, a patient without response fluctuations and without troublesome dyskinesias can only score above the threshold at very high LEDD values (above approximately 1900 mg/day), which in itself is a reason for further evaluation. Bhidayasiri et al. (15) recently highlighted the limitations of OFF-time duration as a criterion for DAT eligibility, because duration alone may not reflect how patients experience their OFF periods. D-DATS records only whether response fluctuations are present and combines this item with LEDD as a continuous variable, which may better capture the complexity of treatment response.

Recently, more complex machine learning approaches have been explored for DAT candidate identification. The DELIST-PD study (40) reported an AUC of 0.95 using a CatBoost algorithm, but external validation has not yet been performed and adherence to TRIPOD+AI reporting standards (19) was not evident. D-DATS offers a transparent, externally validated alternative that achieves comparable discrimination using only three easily obtainable clinical parameters. The validated D-DATS provides general neurologists with an evidence-based tool to identify PD patients who may be eligible for referral for DAT. Delayed referral of genuinely eligible patients has been documented repeatedly, and results in a substantial deterioration of quality of life, ability to work, and self-reliance (41,42). On the other hand, false-positive referrals for DAT also have drawbacks. Screening tools with high sensitivity but low positive predictive value may lead to inappropriate referrals and burden the referral network (17,43). D-DATS could reduce inappropriate referrals, improve identification of eligible patients who might otherwise be overlooked, and decrease practice variation among general neurologists. A web calculator is freely available at www.d-dats.com. We have previously proposed a multinational cluster randomized trial, which would examine how use of the screening tool affects patients’ quality of life, as a possible final phase (43).

This study has several strengths. Data were collected prospectively from consecutive patients at non-university hospitals, reflecting the target population for D-DATS. None of the participating centers were involved in the development study. Direct comparison with both the 5-2-1 criteria and MANAGE-PD was performed in the same population. The study was conducted according to the TRIPOD+AI guidelines (19) and recent BMJ methodological guidance on external validation (21).

This study also has limitations. We used expert panel consensus as the reference standard, in which the experts assessed vignettes and thus did not see the patients themselves. As a result, meaningful nuances may have been missed. The expert panel in this study was the same as in the development study (18), which means that the performance of D-DATS may be optimistic. Because the cut-off of 5.8 was selected in the same validation study in which it was tested, the sensitivity and specificity of this cut-off may be overly optimistic. This is being investigated in a follow-up study in which a European expert panel assessed the same vignettes. In the same follow-up study, the pre-specified cut-off of 5.8 will also be tested against the assessments of the European panel. The results of that study are pending.

The primary analysis included only patients with complete data, although sensitivity analyses using imputed data showed consistent results. The limited sample size resulted in relatively wide confidence intervals for some estimates. The number of patients eligible for DAT referral in this study was lower (n=25) than the 30 we had targeted based on our sample size calculation. In addition, the number was lower than the 100 patients with the outcome often recommended for external validation (44). Given the relatively low prevalence of eligibility for DAT referral in routine care, achieving this number would require a substantially larger cohort and would also place a considerably greater burden on the expert panel. All participating centers were located in northeastern Netherlands, which may limit generalizability to other regions or healthcare systems.

MANAGE-PD requires data on the severity and/or frequency of symptoms, which were not collected in this study. The MANAGE-PD classification was therefore based in part on assumptions that, while clinically plausible, could not be formally verified (Supplementary Note 3). The confidence intervals for MANAGE-PD in Table 3 reflect both sampling uncertainty and the uncertainty associated with the random Monte Carlo imputation, whereas the effect of the chosen ranges is presented in Supplementary Note 3.

Finally, D-DATS was developed to identify patients eligible for referral for DAT in general, rather than for specific DAT modalities. Consequently, treatment-resistant tremor, a specific indication for DBS, was not retained as a predictor. General neurologists should be aware that patients with prominent treatment-resistant tremor may benefit from DBS referral, even if they score below the D-DATS threshold.

In conclusion, this external validation study supports the excellent discriminative performance of D-DATS in identifying PD patients eligible for referral for device-aided therapy. D-DATS had higher clinical utility than the 5-2-1 criteria and MANAGE-PD. Implementation of D-DATS in clinical practice will therefore contribute to more appropriate referral of PD patients for DAT.

## Acknowledgements

The authors thank all patients who participated in this study. We gratefully acknowledge the physicians and nurses who contributed to patient recruitment and data collection, including Thilly Kreijkes-van Dijk (Parkinson nurse, Gelre Ziekenhuis Apeldoorn), Else Burgers (neurologist, Gelre Ziekenhuis Apeldoorn), Werner Boekestein (neurologist, Wilhelmina Ziekenhuis Assen), Karin Messak (trainee nurse practitioner, Wilhelmina Ziekenhuis Assen), Mathilde Spoelstra (trainee nurse practitioner, Wilhelmina Ziekenhuis Assen), Eva Kingma (neurologist, Wilhelmina Ziekenhuis Assen), Henk Willem Nijmeijer (neurologist, Ziekenhuisgroep Twente, Almelo), Linda A.M. ter Brake (nurse practitioner, Ziekenhuisgroep Twente, Almelo), Jeroen van Vugt (neurologist, Medisch Spectrum Twente, Enschede), and Hetty Pennings (Parkinson nurse, Medisch Spectrum Twente, Enschede).

Preliminary results from this validation study were presented as abstracts at the International Congress of Parkinson’s Disease and Movement Disorders (2023) and the IAPRD World Congress on Parkinson’s Disease and Related Disorders in Lisbon (2024) (45,46).

This study was funded by the University Medical Center Groningen, Junior Scientific Masterclass (GR-AGIKO 18-02). The funder had no role in study design, data collection, analysis, interpretation, or manuscript preparation.

AI-assisted tools were used for English language editing and support in writing the analysis code. All authors critically read the manuscript and take full responsibility for its content.

## Author contributions

H.R.M. conceived the study, collected and analyzed the data, and wrote the manuscript. E.B. contributed to study design and methodology. A.P., B.v.H., M.v.K., T.M., and T.v.L. served as expert panel members. G.L. contributed to statistical analysis. L.K.T., E.v.W., M.v.O., M.S., A.A.A.C.M.W., M.C.T.-C., and L.D.A.D. contributed to patient recruitment and data collection. T.v.L. and E.B. supervised the project. All authors reviewed and approved the final manuscript.

## Ethics approval

The Medical Ethics Review Committee of the University Medical Center Groningen confirmed (METc 2020/437) that the Medical Research Involving Human Subjects Act (WMO) did not apply to this study (non-WMO declaration). Local approval was obtained at all participating hospitals. Written informed consent was obtained from all patients in the primary analysis. The study was conducted in accordance with the Declaration of Helsinki.

## Patient and public involvement

Representatives of the Dutch Parkinson Patient’s Association contributed to earlier stages of this research line, including the development of D-DATS. They were not involved in the design or conduct of the present validation study.

## Data availability

The anonymized dataset generated during this study is available from the corresponding author upon reasonable request.

## Code availability

The code used for the statistical analysis is available on GitHub (https://github.com/hrmoes/validate-ddats) under a license for non-commercial use. The repository does not contain any patient data. The D-DATS online calculator is freely accessible at www.d-dats.com.

