## Supplementary information for "External validation of D-DATS for device-aided therapy referral in Parkinson’s disease"


#### Contents



- **TRIPOD+AI reporting checklist** **2**
- **Supplementary Note 1: Levodopa equivalent daily dose conversion** **7**
  - Sensitivity analysis under the earlier convention 7
- **Supplementary Note 2: Expert panel and reference standard** **8**
  - Expert panel characteristics 8
  - Expert panel decision-making process 9
  - Patient vignette variables 10
- **Supplementary Note 3: Calculation of MANAGE-PD categories** **11**
  - Overview 11
  - Section 1: Initial screening questions 11
  - Section 2: Levodopa frequency, symptom scoring, and classification 11
  - Results from Monte Carlo simulation 13
  - Limitations of this approach 13
  - Python implementation 13
- **Supplementary Note 4: Retrospective cohort and construction of hybrid cases** **14**
  - Retrospective chart review 14
  - Comparison of retrospective and prospective cohorts 14
  - Construction of hybrid cases 15
  - Impact on sensitivity analyses 17
- **Supplementary Note 5: Selection of the D-DATS cut-off** **18**
  - Youden's J at different cut-off values 18
  - Score-probability curve 19
- **Agreement between the healthcare professional and the expert panel** **20**
- **Supplementary Note 6: Center heterogeneity** **21**
  - Rationale 21
  - Center characteristics 21
  - Interpretation 21
  - Distribution of characteristics across centers 22
- **References** **23**

### TRIPOD+AI reporting checklist

This study reports an external validation of a clinical prediction model. The checklist below follows the TRIPOD+AI (Transparent Reporting of a multivariable prediction model for Individual Prognosis Or Diagnosis plus Artificial Intelligence) statement (1,2). TRIPOD+AI supersedes the original TRIPOD 2015 checklist and applies to all prediction model studies, regardless of whether traditional regression or machine learning methods are used.

The checklist items are reproduced verbatim from the TRIPOD+AI checklist, version 11-January-2024. Items flagged in that checklist as relevant only to the development of a prediction model are marked as not applicable to the present evaluation study.

**Supplementary Table 1.** TRIPOD+AI reporting checklist for this external validation study.

| Item | Section | Checklist item | Reported on page |
| --- | --- | --- | --- |
| **Title** | | | |
| 1 | Title | Identify the study as developing or evaluating the performance of a multivariable prediction model, the target population, and the outcome to be predicted | Title |
| **Abstract** | | | |
| 2 | Abstract | See TRIPOD+AI for Abstracts checklist | Abstract |
| **Introduction** | | | |
| 3a | Background | Explain the healthcare context (including whether diagnostic or prognostic) and rationale for developing or evaluating the prediction model, including references to existing models | Introduction (p. 2) |
| 3b | Background | Describe the target population and the intended purpose of the prediction model in the context of the care pathway, including its intended users (e.g., healthcare professionals, patients, public) | Introduction (p. 2); Methods, Study design (p. 3) |
| 3c | Background | Describe any known health inequalities between sociodemographic groups | Not addressed |
| 4 | Objectives | Specify the study objectives, including whether the study describes the development or validation of a prediction model (or both) | Introduction (p. 2) |
| **Methods** | | | |
| 5a | Data | Describe the sources of data separately for the development and evaluation datasets (e.g., randomised trial, cohort, routine care or registry data), the rationale for using these data, and representativeness of the data | Methods, Study design (p. 3); Methods, Data collection and management (p. 3) |
| 5b | Data | Specify the dates of the collected participant data, including start and end of participant accrual; and, if applicable, end of follow-up | Methods, Study design (p. 3) |
| 6a | Participants | Specify key elements of the study setting (e.g., primary care, secondary care, general population) including the number and location of centres | Methods, Study design (p. 3) |

| Item | Section | Checklist item | Reported on page |
| --- | --- | --- | --- |
| 6b | Participants | Describe the eligibility criteria for study participants | Methods, Participants (p. 3) |
| 6c | Participants | Give details of any treatments received, and how they were handled during model development or evaluation, if relevant | Methods, Participants (p. 3); Methods, Data collection and management (p. 3); Results, Table 1 (p. 9) |
| 7 | Data preparation | Describe any data pre-processing and quality checking, including whether this was similar across relevant sociodemographic groups | Methods, Data collection and management (p. 3); Supplementary Note 1 (p. 7); Supplementary Note 3 (p. 11). Comparability of pre-processing across sociodemographic groups was not assessed |
| 8a | Outcome | Clearly define the outcome that is being predicted and the time horizon, including how and when assessed, the rationale for choosing this outcome, and whether the method of outcome assessment is consistent across sociodemographic groups | Methods, Outcome (p. 4); Supplementary Note 2 (p. 8) |
| 8b | Outcome | If outcome assessment requires subjective interpretation, describe the qualifications and demographic characteristics of the outcome assessors | Methods, Outcome (p. 4); Supplementary Note 2 (p. 8) (Supplementary Table 3, p. 8) |
| 8c | Outcome | Report any actions to blind assessment of the outcome to be predicted | Methods, Outcome (p. 4) |
| 9a | Predictors | Describe the choice of initial predictors (e.g., literature, previous models, all available predictors) and any pre-selection of predictors before model building | n/a (evaluation study) |
| 9b | Predictors | Clearly define all predictors, including how and when they were measured (and any actions to blind assessment of predictors for the outcome and other predictors) | Methods, Predictors (p. 4); Methods, Data collection and management (p. 3); Supplementary Note 2 (p. 8) (Supplementary Table 4, p. 10) |
| 9c | Predictors | If predictor measurement requires subjective interpretation, describe the qualifications and demographic characteristics of the predictor assessors | Methods, Participants (p. 3) (healthcare professionals). Demographic characteristics of the assessors were not recorded |
| 10 | Sample size | Explain how the study size was arrived at (separately for development and evaluation), and justify that the study size was sufficient to answer the research question. Include details of any sample size calculation | Methods, Sample size calculation (p. 5); Discussion (p. 14) |
| 11 | Missing data | Describe how missing data were handled. Provide reasons for omitting any data | Methods, Missing data and sensitivity analyses (p. 5); Supplementary Note 4 (p. 14) |
| 12a | Analytical methods | Describe how the data were used (e.g., for development and evaluation of model performance) in the analysis, including whether the data were partitioned, considering any sample size requirements | n/a (evaluation study) |

| Item | Section | Checklist item | Reported on page |
|---|---|---|---|
| 12b | Analytical methods | Depending on the type of model, describe how predictors were handled in the analyses (functional form, rescaling, transformation, or any standardisation) | n/a (evaluation study) |
| 12c | Analytical methods | Specify the type of model, rationale, all model-building steps, including any hyperparameter tuning, and method for internal validation | n/a (evaluation study) |
| 12d | Analytical methods | Describe if and how any heterogeneity in estimates of model parameter values and model performance was handled and quantified across clusters (e.g., hospitals, countries). See TRIPOD-Cluster for additional considerations | Methods, Missing data and sensitivity analyses (p. 5); Supplementary Note 6 (p. 21) |
| 12e | Analytical methods | Specify all measures and plots used (and their rationale) to evaluate model performance (e.g., discrimination, calibration, clinical utility) and, if relevant, to compare multiple models | Methods, Statistical analyses (p. 6) |
| 12f | Analytical methods | Describe any model updating (e.g., recalibration) arising from the model evaluation, either overall or for particular sociodemographic groups or settings | Methods, Calibration (p. 6) |
| 12g | Analytical methods | For model evaluation, describe how the model predictions were calculated (e.g., formula, code, object, application programming interface) | Methods, Calibration (p. 6); Supplementary Note 5 (p. 18); www.d-dats.com |
| 13 | Class imbalance | If class imbalance methods were used, state why and how this was done, and any subsequent methods to recalibrate the model or the model predictions | Not addressed; no class-imbalance methods were applied |
| 14 | Fairness | Describe any approaches that were used to address model fairness and their rationale | Not addressed |
| 15 | Model output | Specify the output of the prediction model (e.g., probabilities, classification). Provide details and rationale for any classification and how the thresholds were identified | n/a (evaluation study); the cut-off used for classification and its rationale are reported in Methods, Discrimination and Supplementary Note 5 (p. 18) |
| 16 | Training versus evaluation | Identify any differences between the development and evaluation data in healthcare setting, eligibility criteria, outcome, and predictors | Methods, Study design (p. 3); Results, Comparison with development data (Table 2, p. 10); Discussion (p. 14) |
| 17 | Ethical approval | Name the institutional research board or ethics committee that approved the study and describe the participant-informed consent or the ethics committee waiver of informed consent | Methods (opening paragraph) (p. 3); Ethics approval statement (p. 17) |
| **Open science** | | | |
| 18a | Funding | Give the source of funding and the role of the funders for the present study | Acknowledgements (p. 16) |
| 18b | Conflicts of interest | Declare any conflicts of interest and financial disclosures for all authors | Competing interests statement (p. 17) |

| Item | Section | Checklist item | Reported on page |
|---|---|---|---|
| 18c | Protocol | Indicate where the study protocol can be accessed or state that a protocol was not prepared | Not addressed; a protocol was reviewed by the ethics committee (METc 2020/437) but is not publicly accessible |
| 18d | Registration | Provide registration information for the study, including register name and registration number, or state that the study was not registered | Not addressed; the study was not prospectively registered |
| 18e | Data sharing | Provide details of the availability of the study data | Data availability statement (p. 17) |
| 18f | Code sharing | Provide details of the availability of the analytical code | Code availability statement (p. 18) |
| **Patient & public involvement** | | | |
| 19 | Patient & Public Involvement | Provide details of any patient and public involvement during the design, conduct, reporting, interpretation, or dissemination of the study or state no involvement | Patient and public involvement statement (p. 17) |
| **Results** | | | |
| 20a | Participants | Describe the flow of participants through the study, including the number of participants with and without the outcome and, if applicable, a summary of the follow-up time. A diagram may be helpful | Results, Participants and outcome (p. 7); Figure 1 (p. 8) |
| 20b | Participants | Report the characteristics overall and, where applicable, for each data source or setting, including the key dates, key predictors (including demographics), treatments received, sample size, number of outcome events, follow-up time, and amount of missing data. A table may be helpful. Report any differences across key demographic groups | Results, Patient characteristics (Table 1, p. 9); Supplementary Note 6 (p. 21) (Supplementary Table 11, p. 21). Differences across key demographic groups other than by center were not reported |
| 20c | Participants | For model evaluation, show a comparison with the development data of the distribution of important predictors (demographics, predictors, and outcome) | Results, Comparison with development data (Table 2, p. 10) |
| 21 | Model development | Specify the number of participants and outcome events in each analysis (e.g., for model development, hyperparameter tuning, model evaluation) | Results, Participants and outcome (p. 7) |
| 22 | Model specification | Provide details of the full prediction model (e.g., formula, code, object, application programming interface) to allow predictions in new individuals and to enable third-party evaluation and implementation, including any restrictions to access or re-use (e.g., freely available, proprietary) | n/a (evaluation study); the regression coefficients are given in Methods, Calibration (p. 6) and the model is freely available at www.d-dats.com |

| Item | Section | Checklist item | Reported on page |
|---|---|---|---|
| 23a | Model performance | Report model performance estimates with confidence intervals, including for any key subgroups (e.g., sociodemographic). Consider plots to aid presentation | Results, Performance of D-DATS (p. 10); Results, Comparison of screening tools (Table 3, p. 13); Supplementary Table 9 (p. 18). Performance in sociodemographic subgroups was not estimated |
| 23b | Model performance | If examined, report results of any heterogeneity in model performance across clusters. See TRIPOD-Cluster for additional details | Results, Discrimination (p. 10); Supplementary Note 6 (p. 21) |
| 24 | Model updating | Report the results from any model updating, including the updated model and subsequent performance | Results, Calibration (p. 12) |
| **Discussion** | | | |
| 25 | Interpretation | Give an overall interpretation of the main results, including issues of fairness in the context of the objectives and previous studies | Discussion (p. 14). Issues of fairness were not considered |
| 26 | Limitations | Discuss any limitations of the study (such as a non-representative sample, sample size, overfitting, missing data) and their effects on any biases, statistical uncertainty, and generalizability | Discussion (p. 14) |
| 27a | Usability of the model in the context of current care | Describe how poor quality or unavailable input data (e.g., predictor values) should be assessed and handled when implementing the prediction model | n/a (evaluation study) |
| 27b | Usability of the model in the context of current care | Specify whether users will be required to interact in the handling of the input data or use of the model, and what level of expertise is required of users | n/a (evaluation study) |
| 27c | Usability of the model in the context of current care | Discuss any next steps for future research, with a specific view to applicability and generalizability of the model | Discussion (p. 14) |

Checklist items reproduced from Collins GS, Moons KGM, Dhiman P, et al. BMJ 2024;385:e078378, version 11-January-2024. British spellings in the item wording are those of the original instrument.

This is an external validation of an existing prediction model (Type 4) using traditional logistic regression. Although TRIPOD+AI was originally developed to encompass AI/ML methods, it supersedes the original TRIPOD 2015 checklist (1,2) and applies to all prediction model studies regardless of methodology.

Eight items are not applicable because this is an evaluation rather than a development study: 9a, 12a, 12b, 12c, 15, 22, 27a, and 27b. Five items are applicable but are not addressed by this study: 3c (known health inequalities between sociodemographic groups), 13 (class imbalance, for which no methods were applied), 14 (fairness), 18c (a publicly accessible protocol), and 18d (study registration). Three further items are addressed only in part: 7 and 20b, which additionally ask for comparability and for differences across sociodemographic groups, and 23a, which additionally asks for performance estimates in key subgroups. All remaining items are reported.

### Supplementary Note 1: Levodopa equivalent daily dose conversion

Conversion factors were taken from Jost et al. (3). Two situations encountered in the medication records are not determined by those factors, and were handled as follows.

**Supplementary Table 2.** Additional explanation of the calculation of the levodopa equivalent daily dose (LEDD).

| Situation | Approach used |
| --- | --- |
| Entacapone, including the entacapone component of combination tablets | For the LEDD calculation, we pragmatically applied the 33% increment to the total oral levodopa subtotal, not only to the doses in which entacapone was administered concurrently. |
| As-needed doses, including dispersible levodopa | Counted as a maximum of one administration per day, in accordance with the data processing in the development cohort (4). |

#### Sensitivity analysis under the earlier convention

In the D-DATS development study, we used LEDD values for the logistic regression analysis that we had calculated according to the convention of Esselink et al. (5). Following the publication of the D-DATS development study, Jost et al. (3) published updated conversion factors. Since the conversion factors by Jost et al. are the most up-to-date, we used them for the current validation study. For the sake of completeness, we also examined what the discrimination of D-DATS would be with LEDD according to the convention of Esselink et al.

The mean LEDD in the complete-case cohort (N=164) was 853 mg/day with conversion factors by Jost et al. and 830 mg/day according to the convention of Esselink et al. D-DATS scores with LEDD according to the convention of Esselink et al. were correspondingly slightly lower, while discrimination remained unchanged (AUROC 0.94 under both conventions).

### Supplementary Note 2: Expert panel and reference standard

#### Expert panel characteristics

The expert panel was identical to the development study (4). Panel characteristics at the time of the validation study (2022-2023) are shown below.

**Supplementary Table 3.** Characteristics of the five expert panel members at the time of the validation study.

| Characteristic | N = 5 |
| --- | --- |
| Male sex | 3 (60%) |
| Years being a PD neurologist | 12 (9-23) |
| PD patients treated per month | 50 (50-200) |
| Total number of PD patients in practice | 800 (250-1500) |
| **Estimated proportion of PD stages** | |
| Early-stage PD patients | 30% (25-40) |
| Mid-stage PD patients | 40% (30-50) |
| Late-stage PD patients | 30% (20-45) |
| **Estimated proportion across treatment modalities** | |
| Oral or transdermal medication only | 90% (69-93) |
| DBS | 3% (0-20) |
| CSAI | 4% (2-7) |
| LCIG | 5% (0-9) |

Values are expressed as number (percentage) or median (range). CSAI = continuous subcutaneous apomorphine infusion; DBS = deep brain stimulation; LCIG = levodopa/carbidopa intestinal gel; PD = Parkinson’s disease.

The panel included experts with complementary DAT experience: TvL (DBS, LCIG, CSAI; academic center, UMCG), MvK (LCIG; Isala), BvH (LCIG, CSAI; Frisius MC), AP (CSAI; Treant), and TM (CSAI; Antonius). None of the experts received compensation for their participation in the study.

#### Expert panel decision-making process

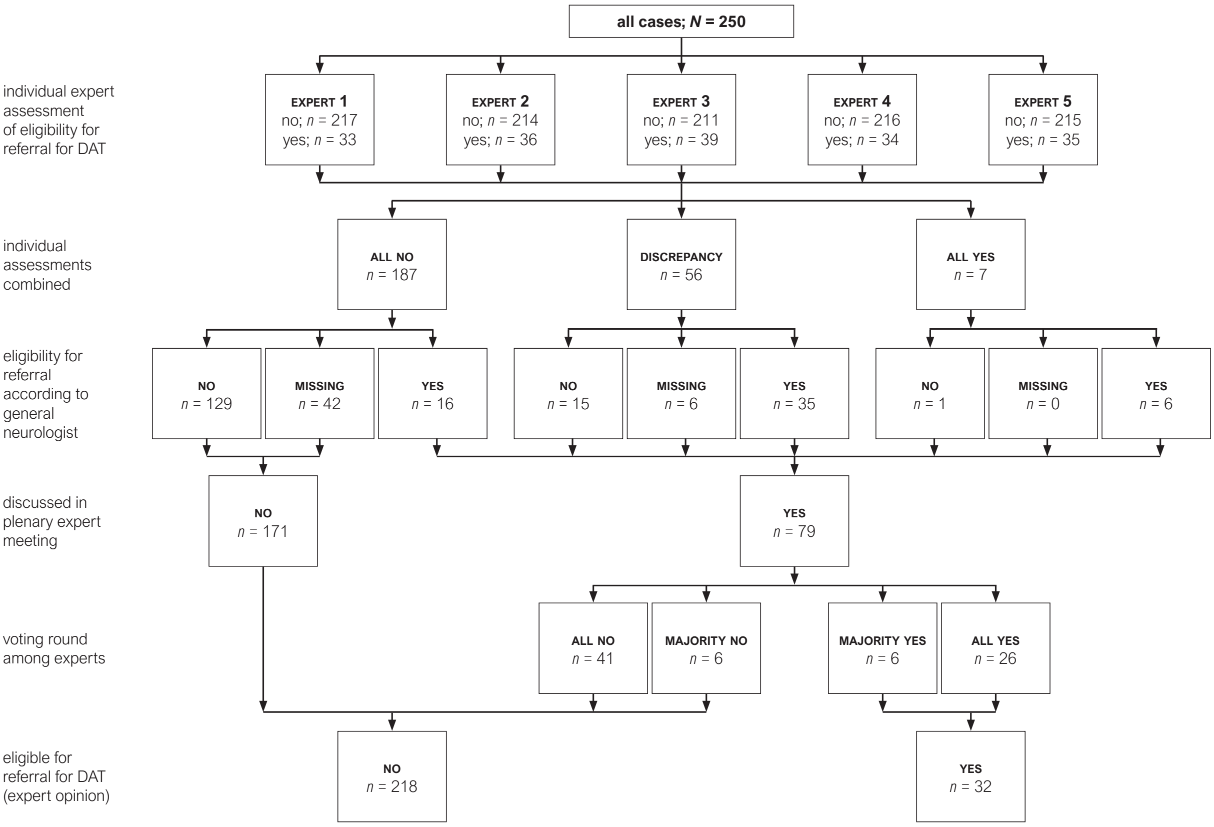



**Supplementary Fig. 1.** Two-step expert panel assessment process for determining eligibility for device-aided therapy referral. The flowchart shows all 250 assessed vignettes, comprising 164 complete cases (primary analysis) and 86 hybrid cases (sensitivity analysis); the assessment methodology was identical for both groups. Step 1: Each expert independently assessed all patient vignettes using a standardized interactive PDF form. Step 2: Plenary discussion of all cases in which either the healthcare professional or any expert indicated potential eligibility (n=79). Final verdicts were determined by consensus; when consensus could not be reached, majority voting was used (n=12 cases). Of the 250 vignettes, 32 (12.8%) were deemed eligible for DAT referral; in the primary analysis (complete cases only), 25 of 164 patients (15.2%) were deemed eligible.

#### Patient vignette variables

All variables listed below were presented to the expert panel on a standardized one-page vignette (interactive PDF form). The vignette layout is available from the corresponding author upon request.

**Supplementary Table 4.** Variables presented to the expert panel on the standardized patient vignette.

| Vignette section | Variable | Response format | Source |
| --- | --- | --- | --- |
| **Demographics** | | | |
| | Sex | male / female | medical records |
| | Birth year (age) | year (years) | medical records |
| | Year of PD diagnosis (disease duration) | year (years) | medical records |
| | Living situation | categorical | patient questionnaire |
| | Partner | yes / no | patient questionnaire |
| | Caregiver | yes / no; if yes, specify | patient questionnaire |
| **Motor symptom assessment (HCP)** | | | |
| | Response fluctuations | no / predictable / unpredictable | HCP assessment |
| | Treatment-resistant tremor | no / yes | HCP assessment |
| | Troublesome dyskinesias | no / yes; if yes, hours per day | HCP assessment |
| | Off-periods | no / yes; if yes, hours per day | HCP assessment |
| | ADL impairment | no / mild / moderate / severe | HCP assessment |
| | Dysarthria during on | no / yes | HCP assessment |
| | Freezing during on | no / yes | HCP assessment |
| | Impaired balance during on | no / yes | HCP assessment |
| **Non-motor symptom assessment (HCP)** | | | |
| | Visual hallucinations | no / yes | HCP assessment |
| | Impulse control disorders | no / yes | HCP assessment |
| | Depression / anxiety | no / yes | HCP assessment |
| | PD dementia | no / mild / moderate / severe | HCP assessment |
| **Medication** | | | |
| | Current medication regimen | free text (unedited) | medical records |
| | Medication changes in past year | free text | medical records |
| **NMS-Quest (patient)** | | | |
| | Total score | 0-30 | patient questionnaire |
| | 30 individual items (see NMS-Quest manual) | no / yes / don't know | patient questionnaire |
| **PDQ (patient)** | | | |
| | Total score (10 items) | 0-40 | patient questionnaire |
| | 10 individual items (see note below) | never / occasionally / sometimes / often / always | patient questionnaire |
| **Medical history** | | | |
| | Comorbidities and surgical history | free text | medical records |

HCP = healthcare professional; NMS-Quest = Non-Motor Symptoms Questionnaire; PD = Parkinson's disease; PDQ = Parkinson's Disease Questionnaire (10 items: eight selected from the PDQ-39, plus two added ADL items on eating or drinking and on getting out of bed or a car. The eight PDQ-39 items concern leisure activities, dressing, depressed mood, close relationships, concentration, communication, muscle cramps, and embarrassment in public). Note: the levodopa equivalent daily dose (LEDD), levodopa intake frequency, and D-DATS score were not calculated or presented on the vignettes.

### Supplementary Note 3: Calculation of MANAGE-PD categories

#### Overview

We used the published MANAGE-PD algorithm (6) and the descriptions at www.managepd.com and www.managepd.eu to write a Python script that automatically calculates the MANAGE-PD scores. The algorithm has two sections. Section 1 uses five questions to screen for inadequate control. Section 2 scores the symptom domains (on frequency, severity, or level of independence) and determines the final category. We describe both below.

#### Section 1: Initial screening questions

For each of the following five questions, we assigned a score of 1 (present) or 0 (absent):

**Supplementary Table 5.** Scoring of the five initial screening questions in Section 1 of the MANAGE-PD algorithm.

| Question | Criterion | Score assignment |
| --- | --- | --- |
| [a] Levodopa frequency | Daily levodopa intake frequency $\geq 5$ | 1 = yes, 0 = no |
| [b] Off-time | Off-time $\geq 2$ hours/day | 1 = yes, 0 = no |
| [c] Unpredictable fluctuations | Unpredictable response fluctuations present | 1 = yes, 0 = no (including predictable) |
| [d] Troublesome dyskinesias | Troublesome dyskinesias present | 1 = yes, 0 = no |
| [e] ADL limitations | HCP-reported ADL limitations (at least mild), OR patient-reported “occasionally”/“sometimes”/“often”/“always” on any of the four ADL-related PDQ questions (leisure activities, dressing, eating or drinking, getting out of bed or a car) | 1 = yes, 0 = no |

If a patient scored 0 on all five questions, the final classification was MANAGE-PD score 1. If a patient scored 1 on at least one question, the patient proceeded to Section 2.

#### Section 2: Levodopa frequency, symptom scoring, and classification

##### Levodopa frequency

Patients who took levodopa 3 or fewer times per day and scored 1 on at least one Section 1 question were classified as MANAGE-PD score 2. Patients who took levodopa 4 or more times per day and scored 1 on at least one Section 1 question proceeded to symptom scoring.

##### Symptom scoring with Monte Carlo simulation

The MANAGE-PD algorithm asks for the severity and/or frequency of each symptom domain. In our study, we did not collect data on severity and frequency separately, so this information was missing from our dataset. We therefore imputed the missing values using a Monte Carlo simulation with 1000 iterations, in which we calculated the MANAGE-PD scores for all patients in each iteration. We used a fixed random seed of 42. Unless otherwise stated, we selected the values randomly, with equal probability for each possible outcome.

The variation across the different Monte Carlo draws reflects genuine uncertainty due to the missing severity and frequency data. We therefore did not first average the Monte Carlo simulations. We performed 1000 bootstrap resamples, in which patients were selected with replacement. For each selected patient, we determined the MANAGE-PD classification using a single Monte Carlo draw. For each resample, we calculated the sensitivity, specificity, and positive predictive value (PPV) against the expert panel reference standard. The point estimate is the mean across all resamples, with the 95% confidence interval (2.5th to 97.5th percentile).

##### Assumptions for missing data

Section 1 asks about four symptom domains: unpredictable fluctuations, off-time, troublesome dyskinesias, and ADL limitations. If the answer was “yes,” Section 2 included an assessment of severity, frequency, or level of independence. If the answer was “no,” we assigned a score of 0. We always scored the other four domains (non-motor symptoms, freezing of gait, hallucinations, and falls) in Section 2.

- **Unpredictable fluctuations.** If unpredictable fluctuations were present according to the HCP, we set the product of frequency and severity to 3 (the threshold for Route X), because by definition they are at least frequent and at least moderately severe. With $\geq 4$ doses of levodopa per day, unpredictable fluctuations were therefore sufficient for Category 3.
- **Off-time.** Because MANAGE-PD scores off-time on severity alone (1 = mild, 2 = moderate, 3 = severe), we randomly assigned a score of 2 or 3 to patients with $\geq 2$ hours of off-time per day in Section 1, assuming that this is at least moderately bothersome.
- **Troublesome dyskinesias.** The tool scores dyskinesias on frequency alone (1 = rarely, 2 = sometimes, 3 = most of the time or always). When present in Section 1, we randomly assigned a score of 2 or 3 (at least several times per week).
- **ADL limitations.** The tool scores ADL by level of independence (0 = independent in all activities, 3 = totally dependent). We derived the score from the HCP assessment and four patient-reported PDQ questions (see Supplementary Table 5). If the HCP reported moderate or severe limitations, or if the patient answered “often” or “always” to any of the four questions, we randomly assigned a score of 2 or 3 (dependent in some or all activities). If the HCP reported mild limitations, or if the patient answered “sometimes,” we randomly assigned a score of 1 or 2. In all other cases (no HCP-reported limitations and the four questions answered “never” or “occasionally”), the domain scored 0.
- **Non-motor symptoms.** We derived severity from the NMS-Quest total score: 0 indicated no non-motor symptoms, 1-9 mild, 10-19 moderate, and 20-30 severe symptoms. For frequency, we used six PDQ questions (depressed mood, close relationships, concentration, conversation, muscle cramps, embarrassment in the presence of others). Patients who answered “often” or “always” on any of them received a score of 3, and patients who answered “sometimes” received a score of 2. Patients with an NMS-Quest score $\geq 1$ but no frequency information from the PDQ were randomly assigned a score of 1 or 2.
- **Freezing of gait.** We collected no direct data on freezing during “off” periods. If freezing during “on” was present, we scored the frequency as 3 (assuming it also occurred during “off”). If freezing during “on” was absent but “off” periods were present, we randomly assigned the frequency as 0, 1, 2, or 3. When the frequency was greater than 0, we randomly assigned the severity as 1, 2, or 3 (mild, moderate, or severe).
- **Visual hallucinations.** If the HCP reported visual hallucinations, or if the patient reported hallucinations in the past month (NMS-Quest item 14), we randomly assigned the frequency as 2 (sometimes) or 3 (often/always). We randomly assigned the severity as 1 (mild), 2 (moderate), or 3 (severe).
- **Falls.** The algorithm uses a three-point scale for falls (0 = no falls, 1 = one fall, 2 = two or more falls per month). Our data contained only binary information (falls in the past month: yes/no, from NMS-Quest item 21), so patients who had fallen received a score of 1 and patients without falls a score of 0. This simplification scores patients with $\geq 2$ falls as 1 instead of 2. However, because the MANAGE-PD threshold for Category 3 is $\geq 1$, this does

not change the final classification.

##### Classification rules

Patients taking $\geq 4$ doses of levodopa per day who passed Section 1 followed three classification routes in Section 2. In our Python code, we named these routes X, Y, and Z. These labels do not appear in the original algorithm.

1. Route X assigned Category 3 if the frequency × severity product was $\geq 3$ for any of the following domains: unpredictable motor fluctuations, non-motor “off” symptoms, freezing of gait during “off” periods, or hallucinations/psychosis without insight.
2. Route Y assigned Category 3 if the patient did not meet the criteria for Route X but had a score of $\geq 2$ for any of the following domains: off-time, troublesome dyskinesias, or ADL impairment.
3. Route Z assigned Category 3 if the patient met neither the Route X nor the Route Y criteria but had a falls score of $\geq 1$.
4. Patients who met none of these criteria were assigned Category 2.

#### Results from Monte Carlo simulation

In the simulation set (n = 1000 iterations), the median number of patients classified as MANAGE-PD Category 3 was 152 per iteration across all 250 vignettes.

The performance of MANAGE-PD in the 164 complete cases is presented in Table 3 of the main text.

##### Bounds for the imputation ranges

The confidence intervals do not reflect the assumptions and choice of ranges used in the Monte Carlo imputation. Therefore, in the 164 complete cases, we replaced each random draw with the lowest or highest value in the range, respectively. Using the lowest values, 91 patients (55.5%) were classified as Category 3 (sensitivity 96.0%, specificity 51.8%, PPV 26.4%). Using the highest values, 114 patients (69.5%) were classified as Category 3 (sensitivity 96.0%, specificity 35.3%, PPV 21.1%). In both scenarios, the PPV of MANAGE-PD remained well below that of D-DATS at the cut-off of 5.8 (62.2%).

#### Limitations of this approach

Because data on severity and frequency were lacking, we had to make assumptions. We based these on clinically plausible estimates, but we could not verify them against actual data. Due to random assignment, a patient’s classification may vary between Monte Carlo iterations. We used the NMS-Quest as a proxy for the severity of non-motor symptoms, whereas MANAGE-PD uses a different assessment method.

#### Python implementation

We implemented the Monte Carlo simulation in Python. The complete code is available as a Jupyter notebook (see Code availability). Key libraries were NumPy (random numbers) and Pandas (data manipulation).

### Supplementary Note 4: Retrospective cohort and construction of hybrid cases

#### Retrospective chart review

To evaluate potential selection bias in the prospective enrollment and to inform hybrid case construction for sensitivity analyses, a retrospective chart review was performed in December 2022 on 101 consecutive PD patients from the outpatient clinic of one participating center (Center C). The retrospective chart review included a different set of patients than the prospective data collection, ensuring no overlap. The following variables were extracted from electronic medical records: age, sex, duration of PD, levodopa intake frequency (doses per day), and medication regimen (LEDD). LEDD was calculated using the conversion factors by Jost et al. (3), consistent with the prospective validation study.

#### Comparison of retrospective and prospective cohorts

**Supplementary Table 6.** Characteristics of the retrospective chart review cohort (Center C) compared with the prospective validation cohort (complete cases), overall and at Center C.

| Characteristic | Retrospective, Center C (N=101) | Prospective, all centers (N=164) | Prospective, Center C (N=46) |
|---|---|---|---|
| Male sex, n (%) | 68 (67.3%) | 100 (61.0%) | 29 (63.0%) |
| Age, years, mean (SD) | 73.2 (7.7) | 70.2 (8.0) | 70.5 (8.8) |
| Disease duration, years, mean (SD) | 4.4 (4.1) | 6.0 (4.1) | 5.2 (4.3) |
| Intake frequency, doses/day, mean (SD) | 4.1 (1.4) | 4.5 (1.4) | 4.2 (1.4) |
| LEDD, mg/day, mean (SD) | 753 (519) | 853 (464) | 781 (509) |

LEDD calculated using conversion factors by Jost et al. (3).

Both samples consisted of consecutive outpatient visits, and they showed similar demographic profiles. The prospective cohort as a whole had longer disease duration (6.0 vs 4.4 years) and higher LEDD (853 vs 753 mg/day). Within Center C, where the chart review was performed, these differences were small (5.2 vs 4.4 years, 781 vs 753 mg/day). The overall difference reflects the center mix of the prospective cohort, in particular Center D (Supplementary Note 6).

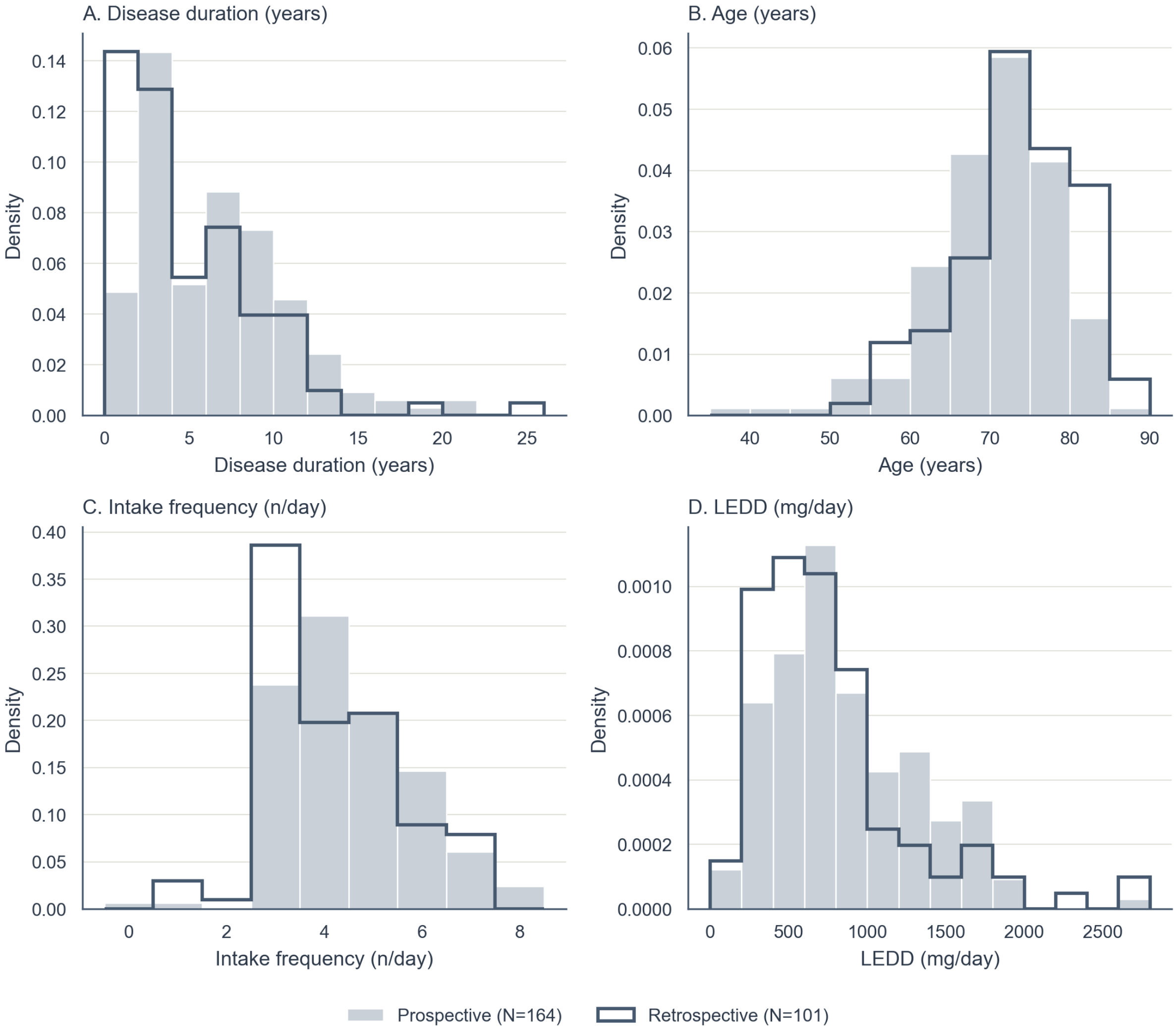


**Supplementary Fig. 2.** Distribution comparison of disease duration, age, intake frequency, and LEDD between the retrospective (N=101) and prospective (N=164) cohorts (density-normalized).

The density-normalized distributions (Supplementary Fig. 2) reveal that age was comparable across cohorts, while the prospective cohort showed a shift towards longer disease duration, higher intake frequency, and higher LEDD. Because both samples were drawn from consecutive outpatient visits, this comparison cannot show whether visit-based sampling overrepresents patients with more advanced disease relative to the full PD population. Such overrepresentation remains plausible, since patients with more advanced disease may attend the outpatient clinic more frequently, and consultation-based prevalence in secondary care should not be read as population prevalence.

#### Construction of hybrid cases

To achieve sufficient statistical power for sensitivity analyses and to assess the consistency of findings across different case-mix scenarios, hybrid cases were constructed by combining 46 incomplete prospective cases (with imputed missing values) and 40 cases randomly selected from the retrospective chart review. The incomplete prospective cases had the same prevalence of DAT referral eligibility as the complete cases (7/46, 15.2%), with longer disease duration (7.9 years) and higher LEDD (962 mg/day). None of the 40 retrospective cases was judged eligible, which lowered the prevalence in the first sensitivity analysis to 12.8%.

#### LEDD-stratified random selection

The 40 retrospective cases were selected by LEDD-stratified random sampling. The stratum above 1100 mg/day was deliberately not sampled, to shift the case-mix of the sensitivity analysis towards less advanced disease. Supplementary Table 7 shows the distribution of the included cases as they stand in the final dataset, in which two cases have an LEDD just above 1100 mg/day.

**Supplementary Table 7.** Levodopa equivalent daily dose (LEDD) of the retrospective cohort and of the 40 retrospective cases included in the sensitivity analyses, by stratum.

| LEDD stratum | Available (N=101) | Included (N=40) |
| --- | --- | --- |
| ≤300 mg/day | 19 (18.8%) | 7 |
| 301-400 mg/day | 10 (9.9%) | 2 |
| 401-900 mg/day | 46 (45.5%) | 25 |
| 901-1100 mg/day | 8 (7.9%) | 4 |
| >1100 mg/day | 18 (17.8%) | 2 |
| Total | 101 | 40 |

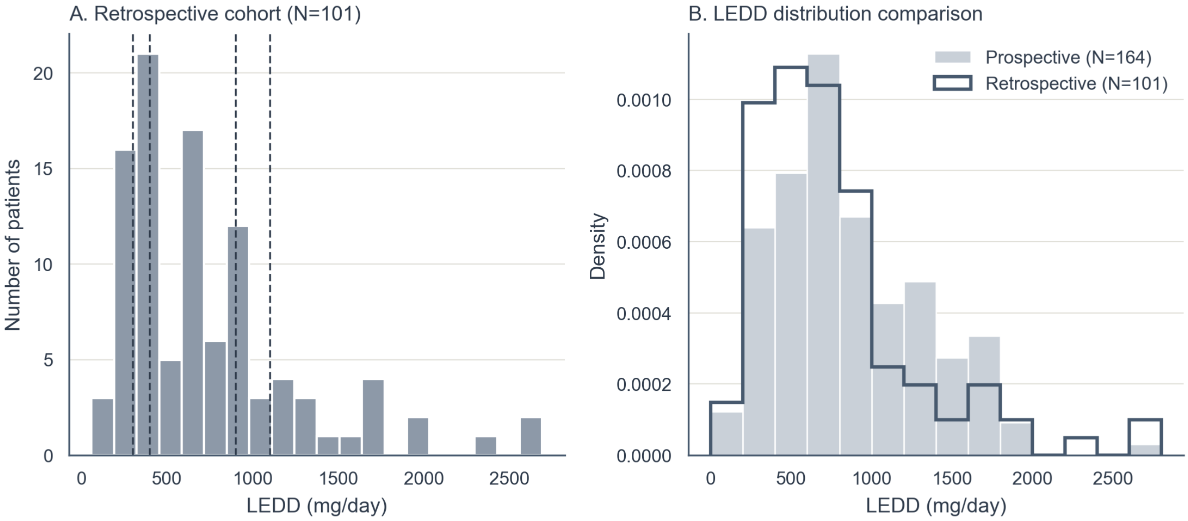



**Supplementary Fig. 3.** LEDD distribution in the retrospective cohort with stratification boundaries used for hybrid case selection.

#### Imputation process

Missing values in the 46 incomplete prospective cases were imputed using a two-step approach. First, clinical characteristics (sex, age, disease duration, LEDD, number of intake occasions, medication data, and questionnaire scores) were imputed using SPSS Statistics with the automatic imputation method, generating a single imputed dataset based on the available associations between all these variables in the validation and developmental studies. Second, for patients who had not provided informed consent (and therefore had no direct NMS-Quest or PDQ data), single imputations were created from the NMS data and PDQ results based on matching with patients who had comparable clinical profiles and similar sum scores.

Based on the imputed data, new unique vignettes could be constructed. The 86 hybrid cases were assessed by the expert panel during the third and final expert meeting (February 2023). The experts were blinded to the distinction between complete and hybrid cases.

This imputation approach generated synthetic vignettes that are not fully reproducible in a strict statistical sense. The primary analysis was therefore performed on complete cases only (N=164), with the hybrid cases (N=86) used exclusively for sensitivity analyses to assess the consistency of findings.

#### Impact on sensitivity analyses

The sensitivity analyses using all 250 vignettes (164 complete + 86 hybrid cases) showed consistent results with the primary analysis:

**Supplementary Table 8.** Discrimination and outcome prevalence in the primary analysis and in the two sensitivity analyses.

| Analysis | N | AUROC (95% CI) | Prevalence |
| --- | --- | --- | --- |
| Primary (complete cases) | 164 | 0.94 (0.90-0.97) | 15.2% |
| Sensitivity 1 (all cases) | 250 | 0.95 (0.93-0.98) | 12.8% |
| Sensitivity 2 (non-Center D) | 210 | 0.97 (0.94-0.99) | 11.0% |

The consistency of findings across these analyses supports the external validity of D-DATS performance.

### Supplementary Note 5: Selection of the D-DATS cut-off

#### Youden's J at different cut-off values

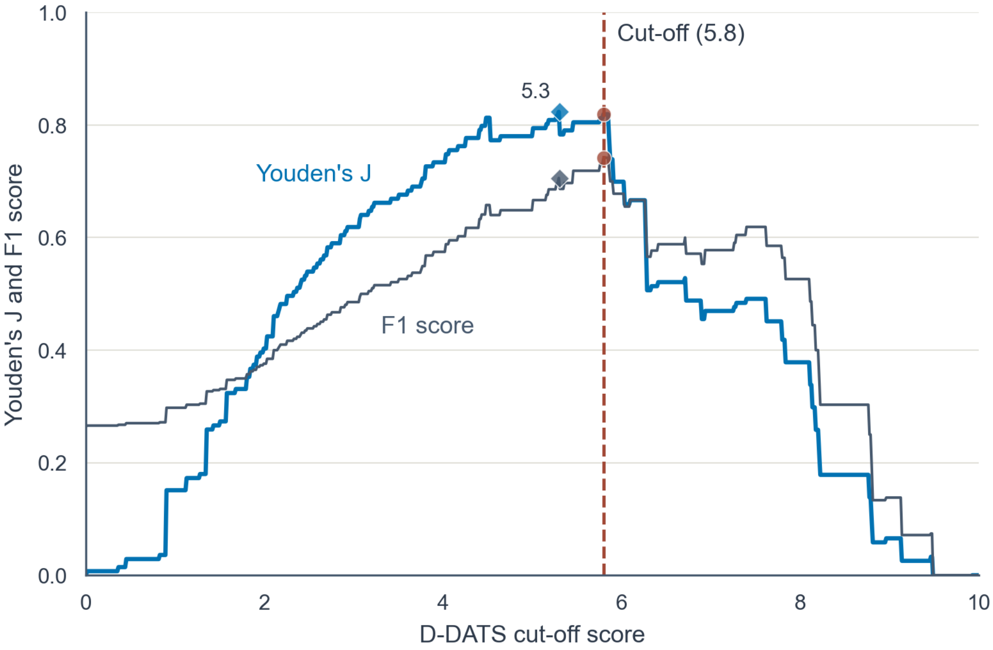


**Supplementary Fig. 4.** Youden's J (sensitivity + specificity - 1) and F1 score as a function of the D-DATS cut-off value in the primary complete-case cohort (N=164). Youden's J was 0.82 at both 5.3 points (diamonds) and 5.8 points (red dots). The F1 score was higher at 5.8 than at 5.3 points (0.74 vs 0.71), so the cut-off of 5.8 points was selected (dashed line).

**Supplementary Table 9.** Classification performance of D-DATS at three potential cut-off values in the primary complete-case cohort (N=164, of whom 25 were eligible for referral): the two cut-offs with the highest Youden's J (5.3 and 5.8) and the arbitrary cut-off value of 6.4 as proposed in the development study (4). Point estimates are the observed proportions with exact (Clopper-Pearson) binomial 95% confidence intervals, as for Table 3 in the main text.

| Cut-off | Sensitivity, % (95% CI) | Specificity, % (95% CI) | PPV, % (95% CI) | NPV, % (95% CI) | Youden's J | F1 |
| --- | --- | --- | --- | --- | --- | --- |
| 5.3 | 96 (80-100) | 86 (79-92) | 56 (40-71) | 99 (95-100) | 0.82 | 0.71 |
| **5.8** | **92 (74-99)** | **90 (84-94)** | **62 (45-78)** | **98 (94-100)** | **0.82** | **0.74** |
| 6.4 | 60 (39-79) | 91 (85-95) | 56 (35-75) | 93 (87-96) | 0.51 | 0.58 |

The cut-off values of 5.3 and 5.8 both had the maximum Youden's J (0.82, rounded to two decimal places). The F1 score was higher at 5.8 (0.74 vs 0.71), and we therefore chose 5.8. Compared with 5.3, this cut-off increased specificity (90% vs 86%) and PPV (62% vs 56%), at the cost of one additional false-negative case (sensitivity 92% vs 96%). The cut-off value of 6.4 from the development study, described in that study as an arbitrary, illustrative threshold, reduced sensitivity to 60% (Youden's J 0.51). Youden's J is the sum of sensitivity and specificity minus 1. The F1 score is the harmonic mean of PPV and sensitivity ($2 \times \text{PPV} \times \text{sensitivity} / (\text{PPV} + \text{sensitivity})$). The F1 score depends on prevalence. The metrics relevant for clinical use are specificity and PPV, including their corresponding confidence intervals.

#### Score-probability curve

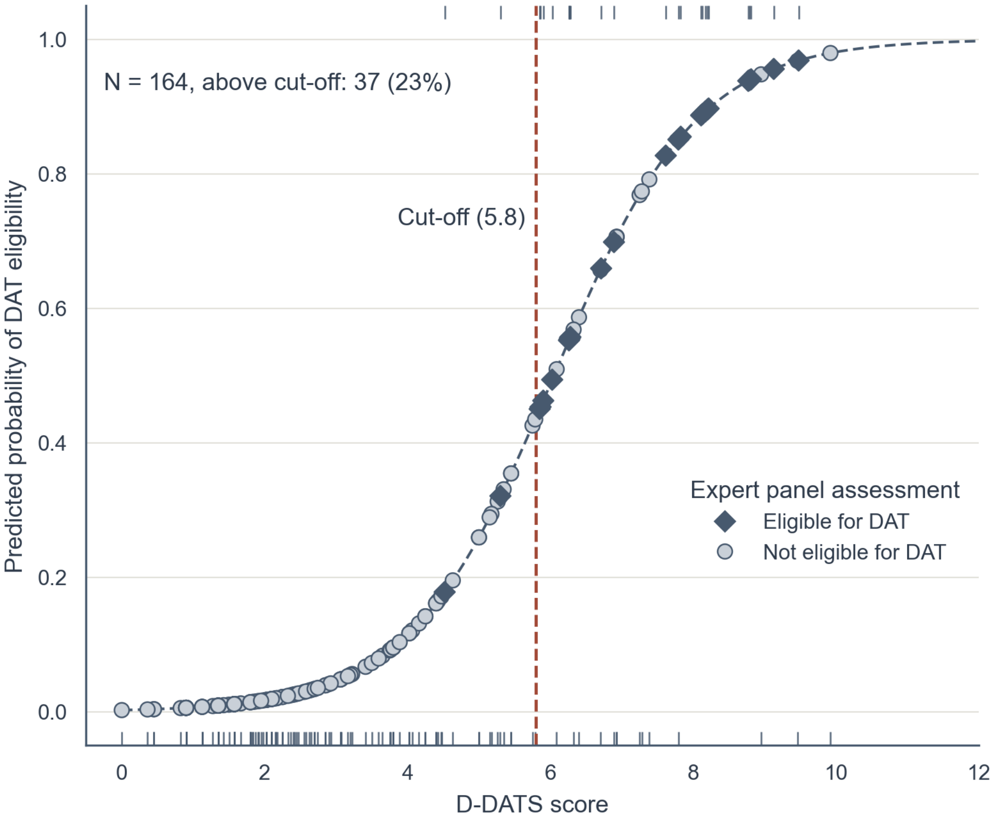


**Supplementary Fig. 5.** The curve illustrates the relationship between the score and the probability of eligibility for referral for DAT according to the D-DATS screening tool. The dashed curve is the logistic function derived from the simplified coefficients for the clinical score (intercept = -6.05, $\beta_{\mathrm{LEDD}} = 0.003$/mg, $\beta_{\mathrm{RF}} = 2$ for response fluctuations, $\beta_{\mathrm{TD}} = 2$ for troublesome dyskinesias). The individual data points are marked according to the expert panel's assessment. The probabilities have not been recalibrated for this cohort.

### Agreement between the healthcare professional and the expert panel

The healthcare professional (HCP) also independently assessed each patient’s eligibility for DAT referral (available for 160 of the 164 patients [97.6%], of whom 46 [28.8%] were assessed as eligible for referral).

**Supplementary Table 10.** Cross-tabulation of HCP assessment versus expert panel verdict (complete cases, N=160).

| | Expert: not eligible | Expert: eligible | Total |
|---|---|---|---|
| HCP: not eligible | 109 | 5 | 114 |
| HCP: eligible | 26 | 20 | 46 |
| Total | 135 | 25 | 160 |

The HCP and the expert panel reached the same assessment for 129 of the 160 patients (80.6%, Cohen’s kappa 0.45). Among the discrepant assessments, it was more common for the HCP to deem a patient eligible and the expert panel not to than the other way around.

### Supplementary Note 6: Center heterogeneity

#### Rationale

One participating center (Center D) offered device-aided therapy (DBS and LCIG) and received tertiary referrals from surrounding hospitals. This may have resulted in a different patient population compared to typical secondary care centers without DAT services. To assess the impact of this center heterogeneity on the study findings, we compared patient characteristics across participating centers.

#### Center characteristics

**Supplementary Table 11.** Patient and disease characteristics by participating center (complete cases only, N=164).

| Characteristic | Center A (N=42) | Center B (N=41) | Center C (N=46) | Center D* (N=35) |
|---|---|---|---|---|
| Male, n (%) | 25 (59.5%) | 28 (68.3%) | 29 (63.0%) | 18 (51.4%) |
| Age, years, mean (SD) | 71.7 (6.3) | 70.3 (7.1) | 70.5 (8.8) | 68.0 (9.7) |
| Disease duration, years, mean (SD) | 4.9 (3.4) | 6.4 (4.9) | 5.2 (4.3) | **7.9 (3.1)** |
| LEDD, mg/day, mean (SD) | 795 (425) | 731 (391) | 781 (509) | **1162 (404)** |
| Intake frequency, doses/day, mean (SD) | 4.2 (1.1) | 4.4 (1.4) | 4.2 (1.4) | **5.3 (1.3)** |
| D-DATS score, mean (SD) | 3.1 (2.2) | 3.0 (2.2) | 3.3 (2.6) | **5.3 (2.3)** |
| Eligible for DAT referral, n (%, 95% CI) | 4 (9.5%, 3.8-22.1%) | 6 (14.6%, 6.9-28.4%) | 8 (17.4%, 9.1-30.7%) | 7 (20.0%, 10.0-35.9%) |

*Center D received tertiary referrals and offered DAT services. Bold values indicate notably higher values compared to other centers.

#### Interpretation

Patients at Center D had longer disease duration (7.9 vs 4.9-6.4 years), higher LEDD (1162 vs 731-795 mg/day), and higher levodopa intake frequency (5.3 vs 4.2-4.4 doses/day) than patients at the other centers. The mean D-DATS score at Center D (5.3) approached the recommended cut-off of 5.8, compared with 3.0-3.3 at the other centers. While Center D had the highest prevalence of eligibility for DAT referral (20.0%, 95% CI: 10.0-35.9%), the confidence intervals overlapped substantially with those of the other centers (range: 3.8-30.7%).

In the Netherlands, some regional hospitals offer DAT themselves in addition to standard secondary PD care. In that regard, the primary validation cohort is representative of real-world practice. In sensitivity analysis 2, excluding Center D (which offered DBS, among other treatments), the AUROC was 0.97 (95% CI: 0.94-0.99), compared with 0.94 (95% CI: 0.90-0.97) in the primary analysis.

#### Distribution of characteristics across centers

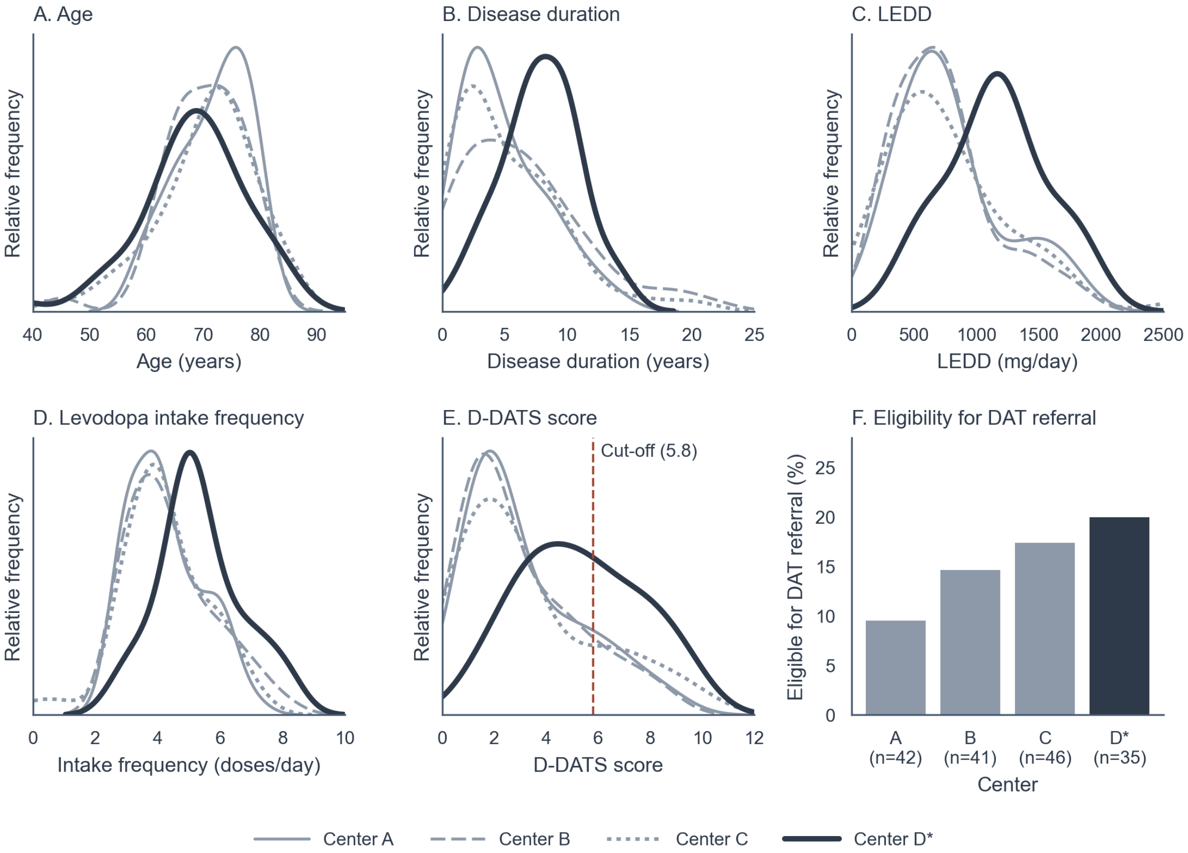


**Supplementary Fig. 6.** Distribution of patient characteristics by participating center (complete cases, N=164). Panel A: Age; Panel B: Disease duration; Panel C: LEDD; Panel D: Levodopa intake frequency; Panel E: D-DATS score (dashed line indicates cut-off at 5.8); Panel F: Prevalence of eligibility for DAT referral. Center D shows a distinct pattern with higher LEDD, longer disease duration, and higher D-DATS scores compared to other centers. *Center D received tertiary referrals and offered DAT services.
